# Multi-Ancestry Cis-Mendelian Randomisation and 83-Subpopulation GenomeIndia Audit of Clinical Biochemistry Biomarkers, One-Carbon/Vitamin B12 Pathways, and Erythrocytic HbA1c Diagnostic Bias

**DOI:** 10.64898/2026.12.19.26371029

**Authors:** Soumyajit Mondal, Atanu Kumar Dutta

## Abstract

**Background:** Clinical biochemistry biomarkers—bilirubin, vitamin B_12_/folate, and HbA_1c_—are routinely interpreted using European-derived reference frameworks despite marked genetic stratification across India’s 83 subpopulations.

**Methods:** We performed multi-ancestry cis-MR (±200 kb) and multi-signal colocalisation (`coloc.abf` and `coloc.susie`) across three clinical modules—bilirubin (*UGT1A1*), one-carbon/B_12_ (*FUT2*, *CUBN*, *TCN2*, *MTHFR*), and erythrocytic HbA_1c_ (*TMPRSS6*, *HFE*, *G6PD*)—triangulated erythrocytic loci against non-UKB MAGIC glycaemic traits and FinnGen R13 T2D, and conducted a calibrated 83-subpopulation GenomeIndia transferability and allele-number-weighted Wahlund audit (*B* = 2,000; *N* = 9,768).

**Results:** *UGT1A1* bilirubin-raising instruments increased cholelithiasis risk (OR 1.113, *P* = 1.28 × 10^−24^) with no clear CAD or T2D effect, though colocalisation was method-dependent (`coloc.abf` PP_H4_ = 0.996 vs. `coloc.susie` minimum pairwise PP_H3_ = 0.999754 across all 30 signal pairs under the reported LD/SuSiE model). *CUBN* (`rs1801222`, `coloc.susie` PP_H4_ = 1.000) lower-B_12_ alleles elevated B_12_-deficiency anaemia odds (EUR LD-adjusted OR 3.523, *P* = 9.60 × 10^−11^; stringent OR 3.821, *P* = 0.060), and SAS *MTHFR* (`rs1801133`, `coloc.susie` PP_H4_ = 1.000) elevated homocysteine (+0.875 SD per 1-SD lower folate) in shared-outcome sensitivity analyses. In Module C, *TMPRSS6*, *HFE*, and *G6PD* lowered MAGIC EUR HbA_1c_ (*P* = 2.12 × 10^−47^, 7.60 × 10^−29^, 6.33 × 10^−5^), with *TMPRSS6* and *HFE* replicating in Genes & Health SAS HbA_1c_, while no clear 2-hour, MAGIC fasting, or Genes & Health random glucose association was detected (uncertainty varying by locus; *G6PD* 2hGlu 95% CI −1.19 to +1.59). *G6PD* showed an inverse association with diagnosed FinnGen R13 T2D (OR 0.301, *P* = 5.21 × 10^−6^), compatible with HbA_1c_ ascertainment effects. Calibrated AN-weighted bootstrapping confirmed subpopulation enrichment for callable *CUBN* (6/18 pLoFs, 17.31×, *P* < 0.0005) and *TMPRSS6* (2/6, 125.69×, *P* = 0.0060), whereas *HFE* (*P* = 0.065) was inconclusive.

**Conclusions:** Erythrocytic loci associate strongly with HbA_1c_ without clear glucose effects, supporting investigation of non-glycaemic HbA_1c_ influences; linked glucose-defined diagnoses are required before establishing numerical clinical screening thresholds.

## 1. Introduction

Routine clinical biochemistry assays—spanning serum bilirubin, vitamin B_12_ and folate indices, and glycated haemoglobin (HbA_1c_)—form the backbone of metabolic, hepatic, and haematological diagnosis worldwide [1, 2]. However, genetic determinants of these biomarkers vary substantially across ancestries, raising two translational risks for South Asian laboratories: first, Eurocentric genetic instruments may fail to capture causal biology in Indian cohorts; second, common non-glycaemic erythrocytic variants can systematically shift HbA_1c_ independently of ambient glycaemia, causing false-negative diabetes screening or inappropriate treatment de-escalation [3–9].

Recent biobank-scale resources—including UK Biobank [10], Pan-UK Biobank [11], NHGRI-EBI GWAS Catalog [12], Genes & Health [13], FinnGen [14], and the 9,768-genome GenomeIndia whole-genome sequencing (WGS) atlas [15]—now enable systematic cross-ancestry evaluation of clinical biochemistry loci. Furthermore, the 17,777-participant GenomeIndia Phenotypes resource across 81 ethnolinguistic populations recently demonstrated that population identity adds substantial explanatory power beyond age, sex, and state, while documenting widespread biochemical variation and non-genetic hepatic plasticity [16].

We therefore designed a two-arm multi-ancestry study across eight canonical clinical biochemistry and nutritional loci grouped into three functional modules: **Module A** (*UGT1A1* bilirubin metabolism and hepatobiliary/cardiometabolic safety), **Module B** (*FUT2*, *CUBN*, *TCN2*, and *MTHFR* one-carbon and vitamin B_12_ transport), and **Module C** (*TMPRSS6*, *HFE*, and *G6PD* erythrocytic HbA_1c_ distortion). By integrating European discovery MR, South Asian *de novo* MR and colocalisation, 83-subpopulation GenomeIndia allele-frequency and Wahlund pLoF auditing, and ecological phenotypic concordance, we establish an ancestry-calibrated interpretive framework for Indian clinical laboratories. This investigation completes a three-part GenomeIndia multi-ancestry translational MR series sharing a harmonised analytical framework—complementing our cardiovascular lipid study of *LPA* and *PCSK9* (Study 1) and our incretin/hepatic/inflammatory drug-target study (Study 2)—by extending the *TMPRSS6*/*HFE*/*G6PD* erythrocytic controls into a dedicated clinical biochemistry diagnostic audit alongside novel *UGT1A1* bilirubin and one-carbon/vitamin B_12_ modules.

## 2. Methods

### 2.1 Study Design and Target Selection

We implemented a two-arm translational framework aligned to GRCh38 [17] across eight loci: **Module A** (*UGT1A1*, chr2:233,760,248–233,773,299), **Module B** (*FUT2*, chr19:48,695,953–48,705,951; *TCN2*, chr22:30,607,077–30,630,712; *CUBN*, chr10:16,823,966–17,129,811; *MTHFR*, chr1:11,785,000– 11,807,000), and **Module C** (*TMPRSS6*, chr22:37,065,005–37,110,890; *HFE*, chr6:26,087,226– 26,098,343; *G6PD*, chrX:154,517,825–154,547,572). All summary-level analyses followed STROBE-MR reporting principles [18] (completed 20-item checklist in Supplementary Table S10).

### 2.2 Arm 1: Multi-Ancestry Cis-MR and Bayesian Colocalisation

*Cis*-acting instruments (*P* < 5 × 10^−8^, minimum eligibility *F* > 10; all retained instruments achieved *F* > 19, range 19.5–68,027.7; complete instrument-level metrics in Supplementary Table S9) were extracted within ±100–250 kb of each gene, with LD clumping at *r*^2^ < 0.001 in primary analyses and *r*^2^ < 0.10 in LD-adjusted IVW sensitivity analyses. Palindromic SNPs with intermediate allele frequencies (EAF 0.42–0.58) were excluded during allele harmonisation, and all continuous exposure and outcome traits were scaled to 1-SD inverse-rank-normalised units. In Module A, total bilirubin instruments were derived from UK Biobank EUR [11], non-UKB EUR sensitivity cohorts, and East London Genes & Health (>50,000 genotyped British Bangladeshi and British Pakistani participants; per-trait blood-index GWAS *N* ≈ 13,900–38,200) [13], tested against cholelithiasis (positive control), MASLD [19], alanine aminotransferase (ALT, 1-SD units), CAD [20], ischaemic stroke [21], and type 2 diabetes (T2D) [14]. In Module B, serum vitamin B_12_, plasma *TCN2* pQTL [22], serum folate, and plasma homocysteine (GME) instruments were tested against on-target deficiency anemias (B_12_-deficiency, folate-deficiency, and megaloblastic anemia), polyneuropathy, red-cell indices (MCH, MCV), CAD, stroke, and T2D. In Module C, *cis*-HbA_1c_ and *cis*-MCH instruments were evaluated against HbA_1c_, MCH, MCV, RBC count, ferritin, fasting glucose (negative glycaemic control), T2D, and CAD. Because several EUR exposure–outcome pairs partially share UK Biobank participants (e.g., ∼35% UKB cohort share in Aragam2022 CAD when paired with UKB exposures; 0% exposure–outcome overlap with non-UKB GCST90012749 bilirubin and partial UKB inclusion in Ghodsian MASLD), weak-instrument overlap bias scales approximately as (overlap fraction) / *F*; given high instrument strength (median *F* > 100), overlap-induced bias is expected to be negligible, and non-UKB EUR bilirubin sensitivity instruments confirmed stability. Causal effects were estimated via Wald ratio or IVW MR in `TwoSampleMR` [23, 24], with LD-adjusted IVW (*r*^2^ < 0.10), weighted median and MR-Egger sensitivity estimators (where ≥3 independent SNPs were available; 43 locus–outcome pairs each), Steiger directionality filtering, and Benjamini–Hochberg FDR correction (Supplementary Table S8). Cross-ancestry heterogeneity between EUR and SAS estimates was evaluated via the two-sample Cochran’s *Q* test, *Q* = (*β*_EUR_ − *β*_SAS_)^2^ / (SE_EUR_^2^ + SE_SAS_^2^) ∼ χ^2^_1_ (*P*_het_). Shared causality was tested using `coloc.abf` [25] with default priors (*p*_1_ = *p*_2_ = 10^−4^, *p*_12_ = 10^−5^) under a uniform graded scheme: PP_H4_ ≥ 0.80 strong colocalisation, 0.50 ≤ PP_H4_ < 0.80 moderate colocalisation, PP_H4_ < 0.50 no support, and PP_H3_ ≥ 0.50 distinct causal signals.

### Multi-Signal Correlated-Variant Sensitivity (cisMR-cML-DP)

To evaluate correlated cis-pleiotropy at multi-signal biomarker loci (*UGT1A1*, *CUBN*, *TMPRSS6*), we applied `cisMR-cML-DP` (Lin & Pan 2024) [26] across ±500 kb windows using zero-UKB (FinnGen R13, MAGIC) and non-UKB bilirubin sensitivity against Aragam2022 CAD (0% exposure–outcome UKB overlap with GCST90012749; Aragam2022 cohort includes ∼35% UKB) (FinnGen R13 cholelithiasis and T2D, Aragam2022 CAD, GME homocysteine, MAGIC HbA_1c_). Separate GCTA-COJO selection (`--cojo-slct`, *P* < 5 × 10^-6^) on exposure (*C*_X_) and outcome (*C*_Y_) defined union sets *m* = |*C*_X_ ∪ *C*_Y_| (requiring |*C*_X_| ≥ 3; κ(**R**) = 4.21–14.20), estimated with B = 100 data perturbations and 10 random starts alongside cisMR-cML-BIC and `GIVW-X` [26]. Single-signal/oligogenic loci (*MTHFR*, *HFE*) and chrX *G6PD* are structurally ineligible for `cisMR-cML`.

Colocalisation provides model- and prior-dependent support for a shared regional signal; it does not verify a causal mutation or establish all MR assumptions. Throughout, we distinguish single-signal `coloc.abf`, multi-signal `coloc.susie` signal-pair posteriors, and analyses without an outcome credible set (`cs2 = 0` fallback). Graded posterior thresholds are defined uniformly as strong support (`PP_H4 ≥ 0.80`), moderate/suggestive (`0.50 ≤ PP_H4 < 0.80`), and distinct signals (`PP_H3 ≥ 0.80`).

### 2.3 Arm 2: GenomeIndia 83-Subpopulation Audit, Wahlund Modelling, and LD Transferability

All 73 autosomal MR instruments, colocalisation leads, and GenomeIndia LD proxies across the seven autosomal loci were aligned to GRCh38 against GenomeIndia (N = 9,768 across 83 subpopulations coded `XX_YYY_N_MM`, where `XX` denotes linguistic family—Indo-European [IE], Dravidian [DR], Austroasiatic [AA], Tibeto-Burman [TB], or African-Origin Admixed Outgroup [CAO]—`YYY` denotes biogeographic region, `N` = `1` tribal or `2` non-tribal, and `MM` denotes subpopulation index) [15] and gnomAD v4 NFE and SAS [27–30]. *G6PD* (chrX) was excluded from open-access autosomal GenomeIndia calls. Subpopulation dispersion was quantified using Hudson *F*_ST_ [31] and PopMin/PopMax ranges. Rare LOFTEE high-confidence (HC) predicted loss-of-function (pLoF) variants [27–30] were aggregated per gene to compute naive pan-Indian Hardy–Weinberg expected homozygosity (*q*_pan_^2^) versus Wahlund-corrected homozygosity (∑*w*_i_*q*_i_^2^). Because finite subpopulation sampling (*K* = 83, mean *n*_i_ ≈ 118 diploids) inflates naive ∑*w*_i_*q̂*_i_^2^ even under panmixia by *E*_null_[Wahlund] ≈ 1 + (1 − *q*)*K*/(2*Nq*), we benchmarked every raw Wahlund ratio against its analytic panmictic null and computed bias-corrected ratios (raw − *E*_null_ + 1), downgrading genes whose raw inflation fell within sampling noise, while noting that between-population allele-frequency dispersion (*F*_ST_) is distinct from within-population inbreeding (*F*_IS_) and that squared summed pLoF frequencies include *trans* compound heterozygotes without individual-level phasing. Cis-LD transferability was quantified using 1000 Genomes [32] Phase 3 EUR and SAS haplotypes for strong EUR tag pairs (*r*^2^_EUR_ ≥ 0.80).

### Core IV Assumptions, Instrument Exceptions, Trait Units, Preregistration, and Bootstrap Specification

MR estimates assume Relevance, Independence, and Exclusion restriction. Two instrument-eligibility nuances are explicitly documented in `s3_harmonised_snp_audit.csv`: EUR *MTHFR* `rs1801133` (*P* = 1.01 × 10^−5^, *F* = 19.5 in BioVU serum folate, *N* = 5,998) was retained as a biologically justified functional-sentinel exception (`p.Ala222Val`, *F* > 10), whereas candidate *FUT2* `rs506897` (G/C, EAF = 0.4776, *F* = 115.7) was excluded during `TwoSampleMR action = 2` harmonisation as an ambiguous palindromic variant; accordingly, EUR *FUT2* estimates are exploratory `action = 1` reference analyses—the sole EUR instrument was excluded under the primary `action = 2` harmonisation procedure, primary *FUT2* inference therefore rests on the non-ambiguous SAS instrument (`rs12973839`, A/C, *F* = 366.3), and EUR reference rows (including descriptive heterogeneity comparisons) are not counted as harmonisation-validated primary evidence or cross-ancestry replication. Continuous exposure/outcome units follow each source release (1-SD rank-INT in Pan-UKBB/Genes & Health/BioVU, vs. `mmol/L` for MAGIC FG/2hGlu and `%` for MAGIC HbA_1c_; Supplementary Table S11) rather than assuming uniform scaling. ’0% UKB overlap’ denotes absence of UK Biobank participants; within-cohort overlap is explicitly tracked per pair (including shared Qatar Genome Program homocysteine and within-Genes & Health SAS pairs). This study was not prospectively preregistered. GenomeIndia Wahlund analyses designate AN-weighted estimation (an inferred chromosome-equivalent denominator of 19,372; *B* = 2,000 parametric binomial bootstrap, seed 42; one-sided upper-tail exceedance proportion *P* = *k* / *B*_valid_, where *k* = count(*W*_sim_ ≥ *W*_obs_) after excluding degenerate zero-allele draws, with *k* = 0 (*B*_valid_ = 2,000) reported as *P* < 1/*B*_valid_ = 0.0005; plus-one correction leaves all α = 0.05 classifications unchanged) as primary and equal-subpopulation weighting as sensitivity, reporting model-projected biallelic pLoF burden.

### 2.4 Ecological Phenotypic Concordance

Aggregate subpopulation-level biochemical distributions were retrieved from the GenomeIndia Phenotypes dashboard (https://ibdc.dbt.gov.in/gipheno/; Mondal et al., 2026) [16] for total bilirubin (N = 15,073; 75 ethnicities), direct bilirubin (N = 13,500; 66 ethnicities), indirect bilirubin (N = 12,470; 65 ethnicities), MCH (N = 12,316; 65 ethnicities), and HbA_1c_ (N = 13,169; 74 ethnicities), noting that MCV, vitamin B_12_, folate, and homocysteine are absent from the 38-trait dashboard. Extreme-phenotype subpopulations were cross-referenced against Arm 2 sentinel allele frequencies.

### 2.5 Ethics Statement

This secondary analysis of de-identified, publicly available summary statistics was granted exemption from Ethics Committee review by the Institutional Ethics Committee (IEC), AIIMS Kalyani (IEC Reference No.: IEC/AIIMS/Kalyani/Certificate/2026/264, dated 14 December 2026), under ICMR National Ethical Guidelines (2017) [33].

### 2.6 Translating Genetic Findings for Clinicians and Public Health Practitioners

To bridge statistical genetics with clinical biochemistry and public health practice, four principles guide interpretation of our results: (1) **Distinguishing causal biomarkers from diagnostic artefacts:** *cis*-MR tests whether lifelong genetic elevation of a routine laboratory test (such as serum bilirubin or homocysteine) genuinely causes downstream organ disease, or whether the test is confounded by red-cell biology [18]; (2) **Non-glycaemic HbA_1c_ bias:** variants in *TMPRSS6*, *HFE*, and *G6PD* shift mean corpuscular haemoglobin (MCH) and erythrocyte lifespan, lowering HbA_1c_ without changing fasting blood glucose—meaning clinicians who diagnose or monitor diabetes using HbA_1c_ alone in anaemic or genetically susceptible Indian patients risk false reassurance and missed hyperglycaemia [3–5]; (3) **Ancestry-specific pharmacogenomics:** high frequencies of *UGT1A1* rs887829 across India carry direct bedside prescribing implications for irinotecan chemotherapy and atazanavir antiretroviral therapy under DPWG and CPIC guidelines [34, 35]; and (4) **Wahlund homozygosity inflation:** endogamous population structure concentrates rare recessive variants in *TMPRSS6*, *HFE*, and *CUBN* into localized Indian communities at 8-fold to 188-fold higher raw homozygous rates (far exceeding finite-sample panmictic expectations) than pan-Indian averages predict [15, 36].

## 3. Results

### 3.1 Module A (*UGT1A1*): Cholelithiasis MR Association, Colocalisation Discordance, and CAD Neutrality

European *UGT1A1* bilirubin-raising instruments (7 SNPs, mean *F* = 10,287) strongly increased cholelithiasis risk (IVW OR = 1.113, 95% CI 1.091–1.136, *P* = 1.28 × 10^−24^; PP_H4_ = 0.995 at `rs1976391` and 0.997 in non-UKB EUR at `rs887829`) and modestly raised ALT (*β* = 0.008 SD units of ALT per 1-SD higher bilirubin, *P* = 0.015; weighted median *β* = 0.008, *P* = 0.024; MR-Egger intercept *P* = 0.724; **Figure 1**, **Table 1**, Supplementary Table S8). Conversely, genetically proxied bilirubin showed null associations with MASLD (Ghodsian OR = 1.031, *P* = 0.187; FinnGen R13 OR = 1.064, *P* = 0.165), CAD (OR = 1.005, *P* = 0.452), and ischaemic stroke (OR = 0.994, *P* = 0.500). A modest EUR T2D association in FinnGen (OR = 1.028, *P* = 1.33 × 10^−3^) did not replicate in Genes & Health SAS *de novo* (OR = 0.999, *P* = 0.992) or Pan-UKBB SAS (OR = 0.985, *P* = 0.817).

**Figure 1.**
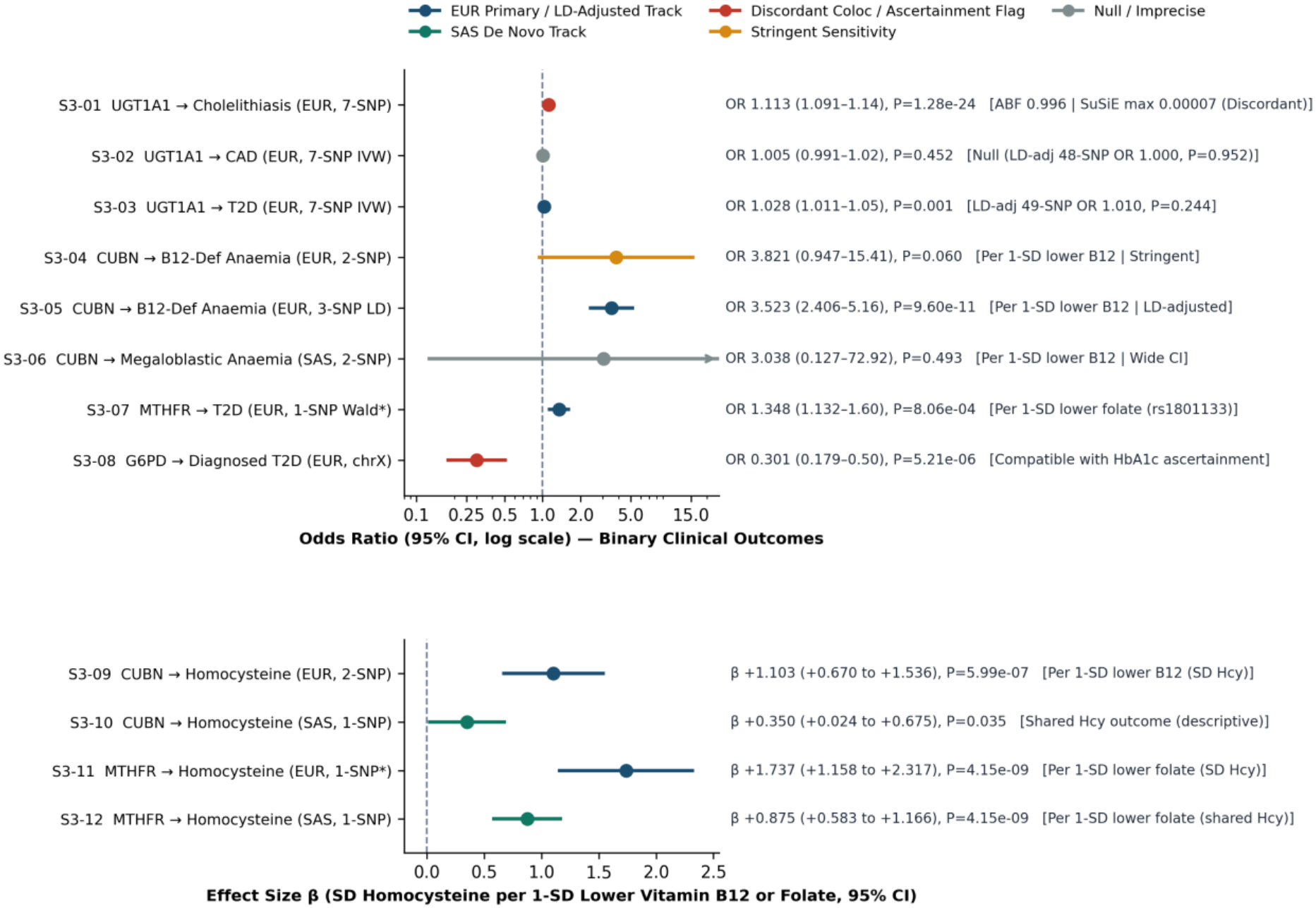
Reconciled Multi-Ancestry Cis-MR Across Hepatic (UGT1A1), One-Carbon/B_12_ (CUBN, MTHFR), and G6PD Tracks (S3-01 to S3-12). Two-panel forest plot generated directly from *`study3_arm1_mr_results.csv`* showing binary odds ratios (Panel A: *UGT1A1* cholelithiasis with ABF/SuSiE discordance, CAD, T2D; *CUBN* B12-deficiency and megaloblastic anaemia per 1-SD lower B12; *MTHFR* T2D per 1-SD lower folate; *G6PD* diagnosed T2D) and continuous homocysteine effects (Panel B: *CUBN* and MTHFR EUR and SAS tracks per 1-SD lower B12 or folate). Asterisk in S3-07/S3-11 denotes rs1801133 functional-sentinel exception (P = 1.01 × 10−5, F = 19.5).

**Table 1.** Primary multi-ancestry cis-MR and Bayesian colocalisation results across Modules A, B, and C (EUR discovery vs. SAS de novo). For MTHFR→Homocysteine, the identical 1-SNP Wald P = 4.15×10^−9^ arises because both tracks project `rs1801133` onto the same GME outcome GWAS (4-SNP LD-adjusted SAS IVW β = 0.741, P = 1.89×10^−3^). †EUR FUT2 estimates are exploratory `action = 1` reference analyses: the sole EUR instrument (`rs506897`) was excluded under the primary `action = 2` harmonisation procedure; primary FUT2 inference therefore rests on the non-ambiguous SAS instrument (`rs12973839`), and EUR reference rows are not counted as harmonisation-validated primary evidence or cross-ancestry replication.

| **Module & Target** | **Exposure / Track** | **Outcome** | **EUR Effect (95% CI)** | **EUR *P*** | **SAS Effect (95% CI)** | **SAS *P*** | **Max PP<sub>H4</sub> (Ancestry)** |
|---|---|---|---|---|---|---|---|
| **A:** *UGT1A1* | Bilirubin | Cholelithiasis [+ctrl] | OR 1.113 (1.091–1.136) | 1.28×10<sup>−24</sup> | OR 0.806 (0.514–1.264) | 0.348 | 0.997 (EUR) |
| **A:** *UGT1A1* | Bilirubin | MASLD (Ghodsian / UKB SAS) | OR 1.031 (0.985–1.080) | 0.187 | OR 1.258 (0.604–2.622) | 0.540 | 0.083 (SAS) |
| **B:** *MTHFR* | Folate (rs1801133) | Plasma Homocysteine | *β* 1.737 (1.158–2.317) | 4.15×10<sup>−9</sup> | *β* 0.875 (0.583–1.166) | 4.15×10<sup>−9</sup> | 1.000 (SAS) |
| **B:** *MTHFR* | Folate (rs1801133) | MCV (UKB EUR / GH SAS) | *β* 0.261 (0.199–0.323) | 1.38×10<sup>−16</sup> | *β* 0.210 (0.097–0.323) | 2.61×10<sup>−4</sup> | 0.822 (SAS) |
| **B:** *CUBN* | Vitamin B<sub>12</sub> | Plasma Homocysteine | *β* 1.103 (0.670–1.536) | 5.99×10<sup>−7</sup> | *β* 0.350 (0.024–0.675) | 0.035 | 1.000 (EUR B<sub>12</sub> Anemia) |
| **B:** *TCN2* | Vitamin B<sub>12</sub> (rs1131603) | B<sub>12</sub> Def. Anemia [on-target] | OR 4.299 (2.402–7.695) | 9.13×10<sup>−7</sup> | OR 0.414 (0.000–712.6) | 0.817 | 0.995 (EUR); 0.910 (SAS MCH) |
| **B:** *FUT2* | Vitamin B<sub>12</sub> | Ischaemic Stroke | OR 0.825 (0.732–0.929)† | 1.54×10<sup>−3</sup>† | OR 1.487 (0.402–5.508) | 0.553 | 0.705 (EUR)† |
| **C:** *TMPRSS6* | *cis*-MCH (rs855791) | HbA<sub>1c</sub> | *β* −0.413 (−0.484 to −0.343) | 1.13×10<sup>−30</sup> | *β* −0.255 (−0.370 to −0.140) | 1.37×10<sup>−5</sup> | 1.000 (EUR); 0.983 (SAS) |
| **C:** *HFE* | *cis*-MCH (EUR vs. SAS *de novo*) | HbA<sub>1c</sub> | *β* −0.397 (−0.432 to −0.362) | 1.14×10<sup>−108</sup> | *β* −0.399 (−0.620 to −0.178) | 3.99×10<sup>−4</sup> | 1.000 (EUR); 0.863 (SAS) |
| **C:** *G6PD* | *cis*-HbA<sub>1c</sub> | MCV (UKB EUR / UKB SAS) | *β* 0.818 (0.566–1.069) | 1.85×10<sup>−10</sup> | *β* 0.470 (0.204–0.736) | 5.30×10<sup>−4</sup> | 0.999 (EUR); 0.866 (SAS) |

Notably, LD-aware multi-signal colocalisation (`coloc.susie`) [37] across the multi-isoform *UGT1A* gene cluster (10 bilirubin × 3 cholelithiasis credible sets) revealed regional allelic heterogeneity: whereas single-causal-variant `coloc.abf` yielded PP_H4_ = 0.9961, `coloc.susie` assigned PP_H3_ = 0.9998 (top pair `rs17863770` vs. `rs1054804`, *r*^2^ = 0.0012; Supplementary Table S12), with minimum pairwise PP_H3_ = 0.999754 (under the reported LD and SuSiE model) and max PP_H4_ = 0.00007 across all 30 credible-set pairs; accordingly, the consistent MR association must be distinguished from model-dependent colocalisation evidence pending locus-specific LD/alignment verification.

### Multi-Signal cisMR-cML-DP Sensitivity

Four of five targeted Study 3 pairs met the |*C*_X_| ≥ 3 threshold (Supplementary Table S12E; *CUBN*–homocysteine had |*C*_X_| = 2 and was skipped; FinnGen R13 and MAGIC are 0% UKB, whereas Aragam2022 CAD includes ∼35% UKB cohort share (0% exposure–outcome UKB overlap with non-UKB GCST90012749 bilirubin) and is treated as a partial-overlap sensitivity track) [26]. For *UGT1A1* total bilirubin vs. cholelithiasis (*m* = 11, κ = 14.20), results were estimator-dependent: `GIVW-X` (θ = +0.271, *P* = 8.14 × 10^-33^) and `cisMR-cML-BIC` (OR 1.171, 95% CI 1.116–1.228, *P* = 1.43 × 10^-10^, flagging 3 invalid SNPs: `rs11563251`, `rs11691827`, `rs12471326`) remained positive, whereas data-perturbation `cisMR-cML-DP` yielded a directionally concordant but statistically inconclusive estimate crossing unity (OR 1.231, 95% CI 0.916–1.652, *P* = 0.168)—mirroring the multi-signal locus complexity revealed by `coloc.susie`. For *UGT1A1* cardiometabolic endpoints, all three multi-signal estimators showed no evidence of a strong effect on CAD (`cisMR-cML-DP` OR 1.008, 95% CI 0.976– 1.041, *P* = 0.627; *m* = 15, *k*_invalid_ = 0) whereas T2D evidence was estimator-dependent (`cisMR-cML-BIC` OR 1.052, 95% CI 1.021–1.084, and `GIVW-X` *P* = 0.001 suggested a modest positive association, while `cisMR-cML-DP` was inconclusive at OR 1.058, 95% CI 0.983–1.139, *P* = 0.133; *m* = 9, *k*_invalid_ = 0—not establishing cardiometabolic equivalence). For Module C *TMPRSS6* (MCH → zero-UKB MAGIC HbA_1c_; *m* = 16, *k*_invalid_ = 0), `cisMR-cML-DP` (β = +0.087 HbA_1c_ % per 1-SD **higher** MCH, 95% CI +0.067 to +0.107, *P* = 5.45 × 10^−17^), `cisMR-cML-BIC` (β = +0.090, *P* = 3.61 × 10^−54^), and `GIVW-X` (β = +0.090, *P* = 1.20 × 10^−43^) were concordant in biological direction with the primary UKB *cis*-MCH track (oriented per 1-SD **lower** MCH, β = −0.413 SD HbA_1c_; opposite sign reflects reversed exposure orientation and native % vs. SD outcome units, and estimated *k*_invalid_ = 0 does not prove absence of all biological pleiotropy).

### 3.2 Module B (*FUT2*, *CUBN*, *TCN2*, *MTHFR*): Cross-Ancestry One-Carbon Replication

Among one-carbon loci (**Figure 1**, **Table 1**), *MTHFR* `rs1801133` showed strong colocalisation with plasma homocysteine in both EUR (PP_H4_ = 0.992–0.999) and SAS (PP_H4_ = 1.000). Notably, the primary 1-SNP Wald ratio yielded an identical *P*-value (*P* = 4.15 × 10^−9^) in EUR (*β* = 1.737, SE = 0.296, *F* = 19.5) and SAS *de novo* (*β* = 0.875, SE = 0.149, *F* = 165.2; *P*_het_ = 0.009): mathematically, because both tracks project the exact same lead SNP (`rs1801133`) onto the same GME homocysteine outcome GWAS, the single-SNP Wald *z*-statistic (*z*_MR_ = *β*_Y_/SE_Y_) is invariant to *β*_X_, while the ∼2-fold larger Genes & Health SAS folate exposure effect halves both *β*_MR_ and SE_MR_. Because both tracks reuse the same GME homocysteine outcome GWAS, they share outcome covariance and do not represent independent outcome replication. Multi-variant 4-SNP LD-adjusted SAS IVW sensitivity supported the homocysteine signal in an LD-adjusted SAS sensitivity analysis using the same outcome GWAS (*β* = 0.741, SE = 0.238, *P* = 1.89 × 10^−3^; Supplementary Table S8). In EUR, *MTHFR* folate-lowering alleles also colocalised with EHR-defined folate-deficiency anemia (PP_H4_ = 0.984–0.998; log-OR *β* = 4.62, SE = 0.95, *P* = 1.11 × 10^−6^—an exploratory sparse-case estimate with wide CI), and showed concordant EUR/SAS effects on MCV (*β* = 0.261, *P* = 1.38 × 10^−16^ in EUR; *β* = 0.210, *P* = 2.61 × 10^−4^ in SAS; PP_H4_ = 0.822) and MCH (*β* = 0.208, *P* = 3.59 × 10^−11^ in EUR; *β* = 0.188, *P* = 8.45 × 10^−4^ in SAS). *CUBN* (`rs1801222` in EUR; `rs12243895`/`rs59169751` in SAS) colocalised with on-target B_12_-deficiency anemia in EUR (PP_H4_ = 1.000) and was directionally concordant in SAS for homocysteine (*β* = 0.350, *P* = 0.035 vs. EUR *β* = 1.103, with a descriptive 3-fold difference between EUR and SAS tracks (formal heterogeneity significance withheld due to shared outcome GWAS dependence; naive Phet = 0.006), MCV (*β* = 0.136, *P* = 0.015), and MCH (*β* = 0.131, *P* = 0.017). *TCN2* `rs1131603` colocalised with on-target B_12_-deficiency anemia in EUR (PP_H4_ = 0.995, OR = 4.299, *P* = 9.13 × 10^−7^) and MCH in Genes & Health SAS (PP_H4_ = 0.910). EUR *FUT2* estimates are exploratory `action = 1` reference analyses (ischaemic stroke OR = 0.825, *P* = 1.54 × 10^−3^, single-signal `coloc.abf` PP_H4_ = 0.705; CAD OR = 0.880, *P* = 5.88 × 10^−3^): because the sole EUR instrument (`rs506897`) was excluded under the primary `action = 2` harmonisation procedure, primary *FUT2* inference rests on the non-ambiguous SAS instrument (`rs12973839`; stroke OR = 1.487, *P* = 0.553; CAD OR = 1.238, *P* = 0.539), and EUR reference rows (and descriptive EUR–SAS heterogeneity comparisons) are not counted as harmonisation-validated primary evidence or as confirming cross-ancestry replication. Across all multi-SNP sensitivity models (43 weighted-median and 43 MR-Egger pairs; Supplementary Table S8), no MR-Egger intercept indicated directional pleiotropy (0/43 pair-level fits [repeated across 129 estimator rows] *P* < 0.05) and 95.3% (366/384) of MR tests passed 100% Steiger directionality.

In multi-signal coloc.susie [37] (*p*_12_ = 10^−5^), both *CUBN* B_12_ → B_12_-deficiency anaemia in EUR (**PP_H4_ = 1.0000** at rs1801222, stable 0.9999 at *p*_12_ = 10^−6^) and *MTHFR* folate → homocysteine in SAS (**PP_H4_ = 1.0000** at rs1801133, stable 1.0000 at *p*_12_ = 10^−6^; EUR coloc.abf PP_H4_ = 0.9918) were confirmed as shared causal signals (Supplementary Table S12).

Because *MTHFR* and *CUBN* EUR and SAS tracks share outcome GWAS summary statistics, naive independent-sample heterogeneity tests (*P*_het_ = 0.009 for *MTHFR*, 0.006 for *CUBN*) omit the shared-outcome covariance term (−2 Cov(*β*_1_, *β*_2_)) and are therefore not interpreted as proven biological ancestry heterogeneity.

### 3.3 Module C (*TMPRSS6*, *HFE*, *G6PD*): Ancestry-Specific Unmasking of HbA1c Bias

In Module C (**Figure 2**, **Table 1**), *TMPRSS6* `rs855791` (*cis*-MCH) strongly lowered HbA_1c_ in both EUR (*β* = −0.413, *P* = 1.13 × 10^−30^) and SAS *de novo* (*β* = −0.255, *P* = 1.37 × 10^−5^ in Genes & Health; PP_H4_ = 0.983 for *cis*-HbA_1c_) with null effects on T2D (*P* = 0.546 EUR; *P* = 0.441 SAS) and SAS fasting glucose (*P* = 0.522). By contrast, EUR *HFE* HbA_1c_ distortion was driven by `rs1800562` (Cys282Tyr; PP_H4_ = 1.000), which failed completely when EUR *cis*-MCH instruments were projected into SAS (*β* = −0.015, *P* = 0.918). Switching to SAS *de novo cis*-MCH (`rs1799945`/`rs2032451`, His63Asp) unmasked robust HbA_1c_ lowering in both Genes & Health SAS (*β* = −0.399, *P* = 3.99 × 10^−4^; PP_H4_ = 0.863 HbA_1c_, 0.893 ferritin) and UKB SAS (*β* = −0.524, *P* = 0.017) without altering fasting glucose (*P* = 0.614) or T2D (*P* = 0.627). *G6PD* instruments (`rs7064040` EUR; `rs183011585` SAS *de novo*) showed concordant erythrocytic shifts in MCV (*P* = 5.30 × 10^−4^ in SAS, PP_H4_ = 0.866) and RBC count (*P* = 1.21 × 10^−4^ in SAS, PP_H4_ = 0.958).

**Figure 2.**
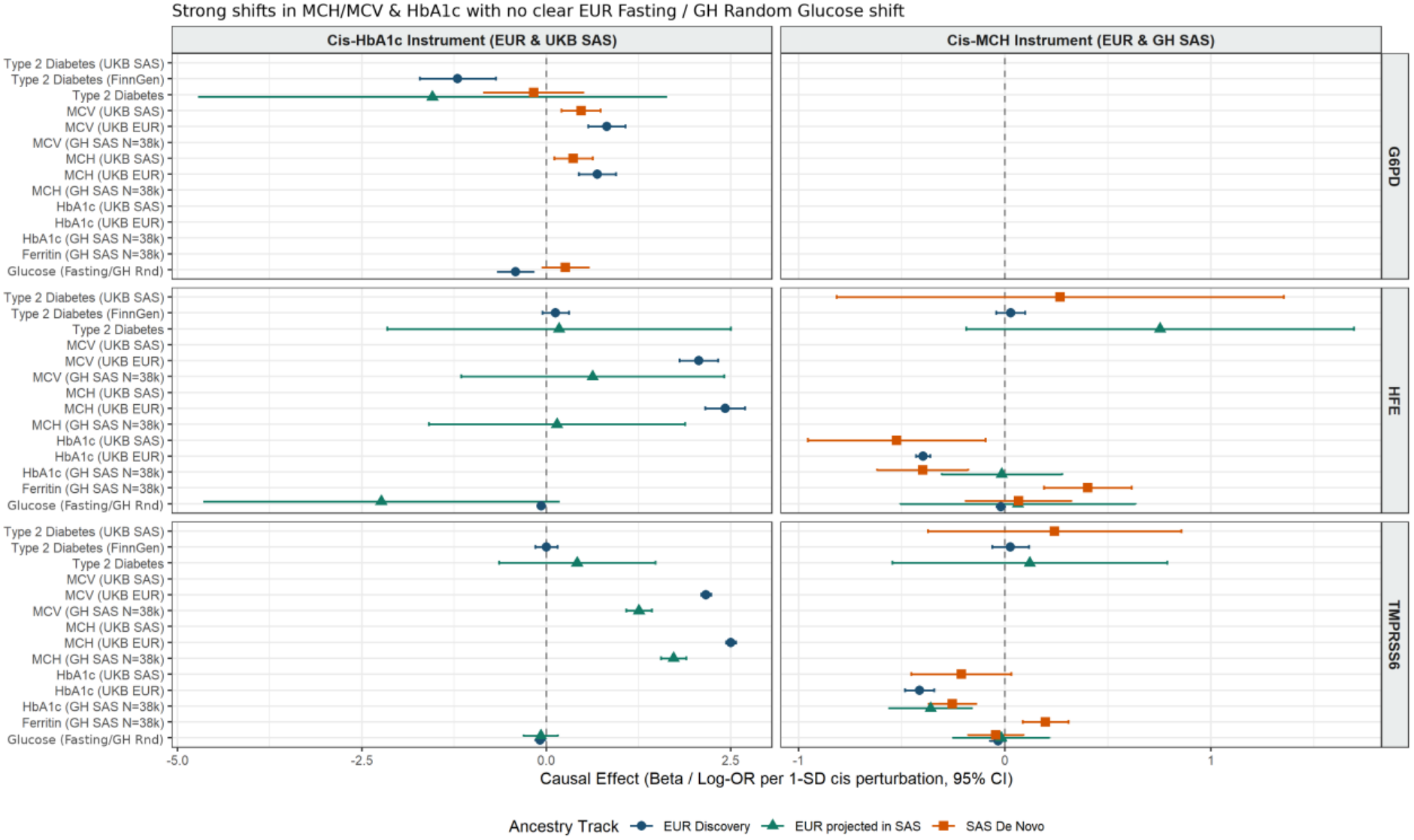
Non-Glycaemic Erythrocytic Distortion of HbA_1c_ Across TMPRSS6, HFE, and G6PD. Strong shifts in MCH, MCV, and HbA_1c_ alongside no clear MAGIC fasting glucose, Genes & Health random glucose, or type 2 diabetes association negative controls across EUR and SAS.

### Non-UKB MAGIC Glycaemic Triangulation and Multi-Signal coloc.susie Confirmation

To verify that *TMPRSS6*, *HFE*, and *G6PD* distort HbA_1c_ independently of true glycaemia and without UK Biobank sample overlap, we triangulated all three loci against zero-UKB-overlap MAGIC trans-ancestral glycaemic GWAS (Chen et al. [38]: MAGIC EUR HbA_1c_ *N* = 146,806, 2-hour post-load glucose `2hGlu` *N* = 63,396, fasting glucose `FG` *N* = 200,622; MAGIC SAS `FG` *N* = 9,343), Genes & Health SAS (HbA_1c_, FG, random glucose; 0% UKB overlap), and FinnGen Release 13 T2D (*N*_eff_ = 292,648; 0% UKB overlap) (Supplementary Table S12; harmonised audit of 2,758 SNP-outcome rows across 277 unique SNPs). All three erythrocytic loci replicated HbA_1c_ lowering in non-UKB MAGIC EUR (*TMPRSS6 β* = −0.246, *P* = 2.12 × 10^−47^; *HFE β* = −0.219, *P* = 7.60 × 10^−29^; *G6PD* MAGIC tag `rs5945186` *β* = −0.379, *P* = 6.33 × 10^−5^), while *TMPRSS6* (*P* = 1.37 × 10^−5^) and *HFE* (*P* = 3.99 × 10^−4^) replicated in Genes & Health SAS HbA_1c_ (no analogous chrX *G6PD* SAS HbA_1c_ summary statistic was available). Across glucose endpoints, **no clear glucose association was detected, with uncertainty varying by locus**: MAGIC EUR 2-hour glucose (*TMPRSS6 P* = 0.167; *HFE P* = 0.533; *G6PD β* = +0.199, 95% CI −1.194 to +1.592, *P* = 0.779—too wide to claim a tightly bounded zero effect), MAGIC EUR fasting glucose (*P* = 0.579–0.999), and MAGIC SAS fasting glucose (*P* = 0.259–0.662). Whereas *TMPRSS6* (OR = 1.001, *P* = 0.992) and *HFE* (OR = 1.125, *P* = 0.225) showed no clear association with FinnGen R13 T2D, *G6PD* showed an inverse association with diagnosed FinnGen R13 T2D (OR = **0.301**, 95% CI 0.179–0.504, *P* = 5.21 × 10^−6^; `rs5945186` OR = 0.314, *P* = 1.04 × 10^−5^). This pattern is **compatible with HbA_1c_-mediated ascertainment effects**, though linked glucose-defined diabetes diagnoses, sex-stratified chromosome-X handling, and allele-function verification are required to distinguish ascertainment bias from alternative explanations. In diagnostic sensitivity checks (Supplementary Table S8), *HFE* → MCH/MCV exhibited a 0% Steiger pass rate—reflecting that erythrocytic MCH/MCV is more proximal to *HFE* iron regulation than downstream HbA_1c_—and MR-Egger intercepts spanned 43 unique exposure–outcome pairs evaluated across 129 total LD-setting/estimator sensitivity rows (non-significant intercepts do not prove absence of pleiotropy). Multi-signal `coloc.susie` [37] confirmed **four independent shared causal pairs** for *TMPRSS6* HbA_1c_ vs. MCH (PP_H4_ = 0.9930–1.0000, led by `rs855791`) and **six independent shared pairs for HFE HbA1c vs. MCH at PPH4 ≥ 0.999993 (eight total pairs ≥ 0.9978, including rs1800562, rs198851/rs1799945, and rs183879)**, contrasted with complete non-colocalisation against MAGIC 2hGlu and FG (`coloc.abf` PP_H4_ ≤ 0.0251); on chromosome X, `coloc.abf` confirmed *G6PD* HbA_1c_–MCV colocalisation (PP_H4_ = 0.9625) vs. non-colocalisation with MAGIC 2hGlu (PP_H4_ = 0.0103).

### 3.4 GenomeIndia 83-Subpopulation Stratification, Wahlund Inflation, and LD Decay

Across 73 autosomal variants, GenomeIndia pan-Indian allele frequencies tracked gnomAD v4 SAS closely (*r* = 0.996, MAE = 0.014) but diverged from NFE (*r* = 0.931, MAE = 0.067) (**Figure 3**, **Table 2**). Marked EUR–India shifts occurred at *CUBN* `rs1801222` (AF = 0.834 vs. 0.640 NFE), *MTHFR* `rs1801133` (0.127 vs. 0.337 NFE), *UGT1A1* `rs887829` (0.412 vs. 0.321 NFE), *TMPRSS6* `rs855791` (0.442 vs. 0.562 NFE), and *HFE* `rs1800562` (0.0018 vs. 0.0710 NFE).

**Figure 3.**
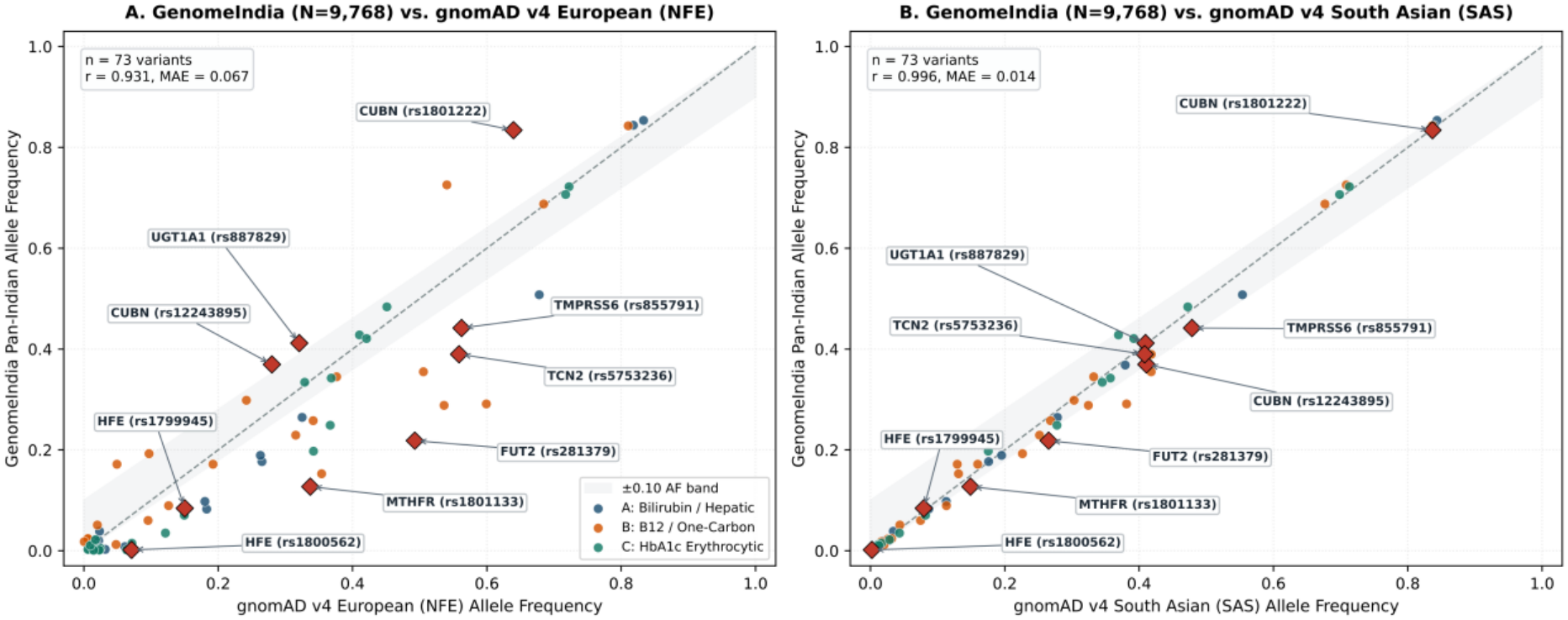
Pan-Indian Allele-Frequency Concordance Across Seven Autosomal Biochemical and Nutritional Loci. GenomeIndia (N = 9,768 WGS) allele frequencies versus gnomAD v4 European (NFE, Panel A) and South Asian (SAS, Panel B) across 73 autosomal variants.

**Table 2.** GenomeIndia 83-subpopulation allele-frequency stratification, calibrated AN-weighted Wahlund pLoF enrichment (B = 2,000, inferred 19,372 chromosome-equivalent denominator; legacy descriptive raw ratios archived in Table S5), and EUR-to-SAS cis-LD transferability across seven autosomal loci.

| **Gene (Sentinel Variant)** | **GI Pan-AF (NFE / SAS)** | **PopMin – PopMax (Peak Subpopulation)** | **Hudson *F*<sub>ST</sub>** | **pLoF Wahlund Inflation (Carriers/100k)** | **EUR→SAS LD Retention (*r*<sup>2</sup> ≥ 0.80)** |
|---|---|---|---|---|---|
| *UGT1A1* (rs887829) | 0.412 (0.321 / 0.410) | 0.098 – 0.540 (Dravidian Eastern Coastal Plains Non-Tribal 07 [DR_ECP_2_07]) | 0.032 | 42.68× [null 20.85×; P = 0.163, NS] (71.3) | 87.0% |
| *FUT2* (rs281379) | 0.219 (0.499 / 0.270) | 0.000 – 0.411 | 0.025 | — (20.6) | 87.5% |
| *TCN2* (rs1131603) | 0.012 (0.048 / 0.020) | 0.000 – 0.049 (Indo-European Northern Riverine Plains Non-Tribal 01 [IE_NRP_2_01]) | 0.012 | 29.00× [null 36.57×; P = 0.689, NS] (30.4) | 45.2% |
| *CUBN* (rs1801222) | 0.834 (0.640 / 0.837) | 0.616 – 0.959 (Dravidian Nilgiri Hills Tribal 01 [DR_NGH_1_01]) | 0.024 | 17.31× [null 5.31×; *P* < 0.0005] (314.7) | 75.6% |
| *MTHFR* (rs1801133) | 0.127 (0.337 / 0.149) | 0.016 – 0.332 (Indo-European Northern Riverine Plains Non-Tribal 01 [IE_NRP_2_01]) | 0.026 | 13.18× [null 14.52×; P = 0.582, NS] (71.3) | 30.3% |
| *TMPRSS6* (rs855791) | 0.442 (0.562 / 0.479) | 0.198 – 0.645 (Indo-European Western Coastal Plains Non-Tribal 03 [IE_WCP_2_03]) | 0.033 | 125.69× [null 17.11×; *P* = 0.0060] (91.4) | 67.5% |
| *HFE* (rs1799945) | 0.084 (0.150 / 0.079) | 0.000 – 0.267 (Austroasiatic Eastern Plateau Tribal 02 [AA_EPL_1_02]) | 0.030 | 122.61× [null 35.54×; *P* = 0.065, NS; 1 var] (20.3) | 85.3% |
| *HFE* (rs1800562) | 0.0018 (0.071 / 0.0022) | 0.000 – 0.020 (Dravidian Western Ghats Tribal 02 [DR_WGH_1_02]) | 0.007 | — | — |

Across the 83 subpopulations (**Figure 4**, **Table 2**), *HFE* `rs1799945` (His63Asp) reached 26.67% in Austroasiatic Eastern Plateau Tribal 02 [`AA_EPL_1_02`] and 21.4% in Tibeto-Burman Brahmaputra Valley Tribal 02 [`TB_BPV_1_02`], whereas `rs1800562` (Cys282Tyr) peaked at just 2.03% in Dravidian Western Ghats Tribal 02 [`DR_WGH_1_02`] and 1.79% in Dravidian Eastern Coastal Plains Non-Tribal 01 [`DR_ECP_2_01`]. *TMPRSS6* `rs855791` spanned 19.81% to 64.51% (Indo-European Western Coastal Plains Non-Tribal 03 [`IE_WCP_2_03`]), and *UGT1A1* `rs887829` spanned 9.82% to 53.97% (Dravidian Eastern Coastal Plains Non-Tribal 07 [`DR_ECP_2_07`]).

**Figure 4.**
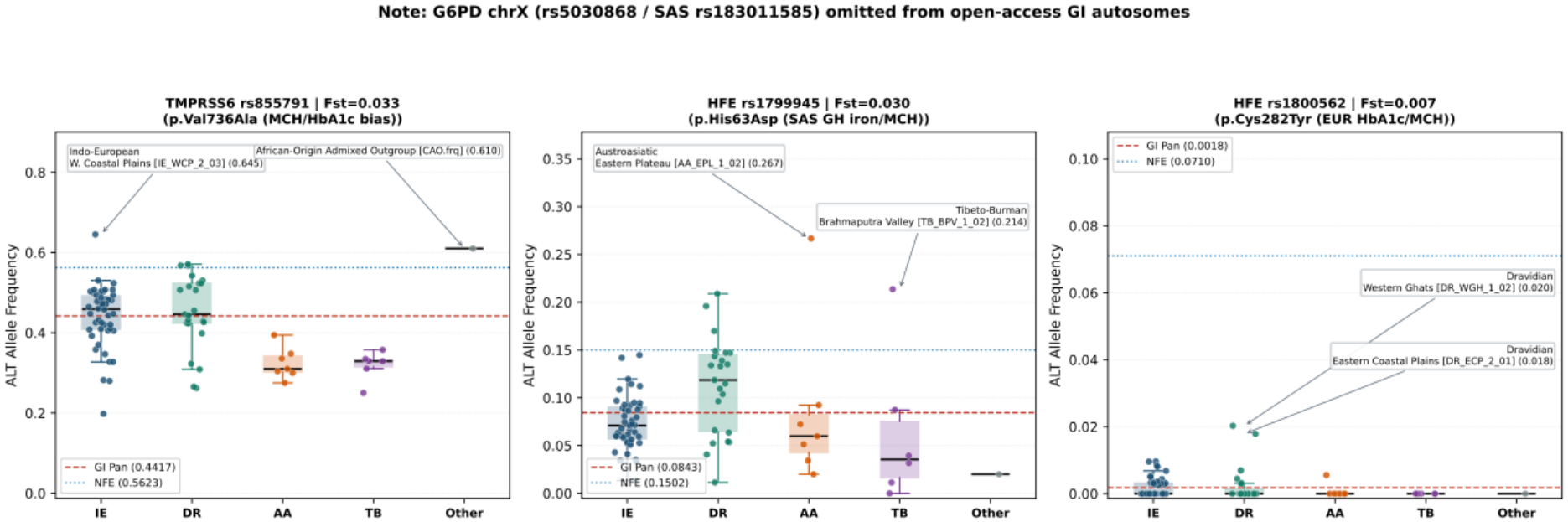
83-Subpopulation Stratification of Erythrocytic HbA_1c_ Bias Variants. Allele-frequency dispersion across Indian linguistic groups for *TMPRSS6* `rs855791`, *HFE* `rs1799945` (His63Asp), and *HFE* `rs1800562` (Cys282Tyr).

Evaluating rare LOFTEE HC pLoF variants against the analytic panmictic sampling-noise null (*E*_null_ = 1 + (1 − *q*)*K*/(2*Nq*); **Figure 5**, **Table 2**, Supplementary Tables S5 and S12) and matched allele-number-weighted (`an_weighted`) parametric bootstrapping (*B* = 2,000) separated genuine localised founder enrichments from finite-sample variance [36]. Under calibrated bootstrapping, genuine above-null subpopulation enrichment was confirmed for *TMPRSS6* (2/6 callable HC pLoFs, **125.69×** vs. null 17.11×, *P* = 0.0060; 91.4 carriers/100,000) and *CUBN* (6/18 callable HC pLoFs, **17.31×** vs. null 5.31×, *P* < 0.0005; 314.7 carriers/100,000), whereas single-variant *HFE* (1/1 callable pLoF, 122.61× vs. null 35.54×, *P* = 0.065), *UGT1A1* (42.68× vs. null 20.85×, *P* = 0.163), *MTHFR* (13.18× vs. null 14.52×, *P* = 0.582), and *TCN2* (29.00× vs. null 36.57×, *P* = 0.689) did not surpass the empirical sampling-noise threshold and are not interpreted as confirmed endogamous enrichment. Concurrently, 1000G EUR-to-SAS strong cis-LD tag retention (*r*^2^_SAS_ ≥ 0.80) dropped to **30.3%** at *MTHFR* and **45.2%** at *TCN2*, compared with **85.3%–87.5%** at *HFE*, *UGT1A1*, and *FUT2* (**Figure 5**).

**Figure 5.**
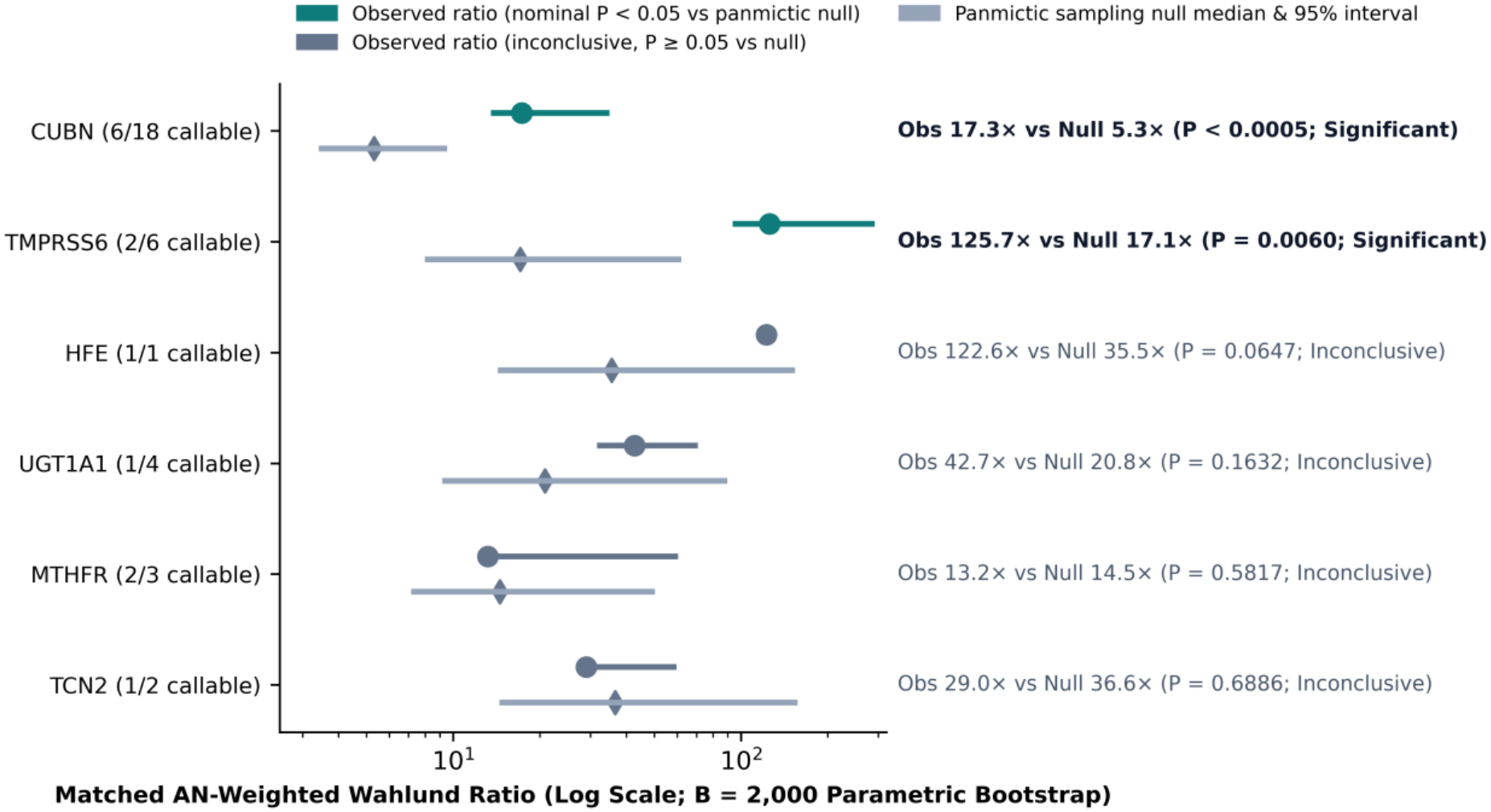
Calibrated Allele-Number-Weighted Wahlund Enrichment Across Study 3 Biochemical and Nutritional Loci. Observed AN-weighted (inferred chromosome-equivalent denominator of `19,372` across 83 GenomeIndia subpopulations) versus `B = 2,000` parametric null Wahlund enrichment ratios, confirming *HFE* (`P = 0.0647`) as inconclusive under calibrated bootstrapping alongside significant enrichments and equal-group sensitivity comparisons.

### Calibrated 83-Subpopulation Wahlund Parametric Bootstrap (B = 2,000)

Using matched-weight parametric bootstrapping (*B* = 2,000, seed 42) across all 83 callable GenomeIndia subpopulations (inferred 19,372 chromosome-equivalent denominator under a minimum-non-zero-AF singleton assumption *`1/min_AF`*; inference conditional on this assumption; 0 violations of the ≥1.000 mathematical bound; non-callable singleton *FUT2* pLoFs and X-linked *G6PD* explicitly flagged as NA without zero-imputation; Supplementary Table S12), allele-number-weighted (`an_weighted`) estimation confirmed genuine between-subpopulation pLoF enrichment beyond finite-sample panmictic drift for *CUBN* 6/18 callable HC pLoFs (observed ratio 17.31×, 95% CI 13.86–34.14 vs. null median 5.31×, empirical *P* < 0.0005; equal-weight 17.51×, *P* = 0.0005; Hudson F_ST_ = 0.0114) and *TMPRSS6* 2/6 callable HC pLoFs (125.69×, 95% CI 95.91–284.88 vs. null 17.11×, *P* = 0.0060; equal-weight 51.64×, *P* = 0.0392; note that the calibrated *CUBN* 6/18 callable-set ratio of 17.31× differs from the earlier total-18-variant descriptive 8.64× summary because singleton variants absent from the 83-subpopulation matrix are excluded rather than imputed as zero). By contrast, ultra-rare callable pLoF burdens in *HFE* (1/1 pLoF, `an_weighted` 122.61× vs. null 35.54×, *P* = 0.065), *UGT1A1* (1/4 pLoF, 42.68× vs. null 20.85×, *P* = 0.163), *MTHFR* (2/3 pLoFs, 13.18× vs. null 14.52×, *P* = 0.582), and *TCN2* (1/2 pLoF, 29.00× vs. null 36.57×, P = 0.689) were statistically indistinguishable from finite-sample panmictic drift.

### 3.5 Ecological Phenotypic Concordance via GenomeIndia Phenotypes

Cross-referencing Arm 2 sentinel frequencies against the 17,777-participant GenomeIndia Phenotypes dashboard confirmed strong genetic-phenotypic alignment for red-cell indices alongside environmental plasticity for bilirubin. For MCH (N = 12,316; median 28.5 pg), the lowest-MCH group, Dravidian Eastern Plateau Tribal 02 [`DR_EPL_1_02`] (median 22.40 pg), carried the third-lowest *TMPRSS6* `rs855791` AF in India (0.2622, rank 81/83), whereas the highest-MCH groups, Indo-European Western Himalayas Non-Tribal 02 [`IE_WHR_2_02`] and Indo-European Western Himalayas Non-Tribal 03 [`IE_WHR_2_03`] (median 30.60 pg), had nearly double that frequency (0.4722 and 0.5068). Similarly, peak-HbA_1c_ (median 6.00%) Dravidian Eastern Coastal Plains Non-Tribal 02 [`DR_ECP_2_02`] exhibited elevated *TMPRSS6* `rs855791` (0.5671).

For total bilirubin (N = 15,073; median 0.50 mg/dL, IQR 0.37–0.70), the lowest-bilirubin subpopulation, Dravidian Nilgiri Hills Tribal 02 [`DR_NGH_1_02`] (median 0.30 mg/dL), showed depleted *UGT1A1* `rs887829` (AF = 0.2838, rank 77/83 vs. pan-mean 0.4060), and peak direct bilirubin (0.30 mg/dL) in Austroasiatic Southern Central Highlands Tribal 01 [`AA_SCH_1_01`] coincided with top-decile `rs887829` (0.5154, rank 4/83). Paradoxically, peak total bilirubin (0.70 mg/dL) in Tibeto-Burman Brahmaputra Valley Tribal 02 [`TB_BPV_1_02`] and Tibeto-Burman North Eastern Range Tribal 01 [`TB_NER_1_01`] occurred despite among the lowest `rs887829` frequencies in India (0.2573, rank 78/83; and 0.1316, rank 82/83), underscoring non-genetic environmental or haplotype-specific bilirubin determinants.

## 4. Discussion

### 4.1 Ancestry-Calibrated HbA1c Interpretation in Indian Clinical Laboratories

Our Module C findings resolve an important diagnostic blind spot in South Asian diabetology. While *TMPRSS6* `rs855791` distorts HbA_1c_ across both Europeans and South Asians without a clear MAGIC fasting glucose, Genes & Health random glucose, or T2D association, *HFE*-mediated HbA_1c_ distortion exhibits complete ancestry-specific instrument validity: European `rs1800562` (Cys282Tyr) is virtually absent in India (0.18%) and fails projection into SAS, whereas *HFE* `rs1799945` (His63Asp) reaches 26.67% in Austroasiatic Eastern Plateau Tribal 02 [`AA_EPL_1_02`] and drives robust HbA_1c_ lowering in South Asians. Because *TMPRSS6* `rs855791` spans a >3-fold frequency gradient (19.8%–64.5%) and *TMPRSS6* rare pLoFs show confirmed above-null Wahlund homozygosity enrichment [36] (125.69× vs. null 17.11×, *P* = 0.0060; whereas single-variant *HFE* pLoF enrichment was inconclusive at *P* = 0.065), reliance on unadjusted HbA_1c_ in high-prevalence Indian subpopulations risks systematic underdiagnosis of diabetes. These aggregate findings motivate evaluating HbA_1c_ alongside glucose-based measures in linked clinical cohorts, particularly where red-cell biology may affect interpretation; this study does not derive a genotype-specific testing algorithm or validate numerical screening thresholds.

In India, where dietary vitamin B_12_ deficiency is endemic and coexists with widespread folate supplementation [7, 8], our *MTHFR*, *CUBN*, and *TCN2* findings align with global genetic meta-analyses showing that *MTHFR*-mediated homocysteine effects are strongly modified by population folate status [9] and underscore the importance of pairing serum B_12_/homocysteine assessment with MCV rather than relying on isolated red-cell indices.

### 4.2 *UGT1A1* CAD Neutrality, Estimator-Dependent T2D, and Subpopulation Bilirubin Plasticity

*UGT1A1* bilirubin elevation causally increases cholelithiasis in Europeans—corroborating Danish population genetics [6]—without conferring protection against MASLD, CAD, or stroke, arguing against pharmacological *UGT1A1* inhibition for cardiometabolic benefit. Ecologically, the decoupling of peak total bilirubin (0.70 mg/dL) from `rs887829` in Tibeto-Burman Brahmaputra Valley Tribal 02 [`TB_BPV_1_02`] and Tibeto-Burman North Eastern Range Tribal 01 [`TB_NER_1_01`] directly echoes Mondal et al.’s (2026) finding that bilirubin and liver enzymes show pronounced geographic plasticity across India [16], cautioning against universal Gilbert syndrome cut-offs without local reference intervals.

### 4.3 One-Carbon & Vitamin B12 Genetics in Vegetarian-Predominant Contexts

*MTHFR* `rs1801133` and *CUBN* (`rs1801222`/`rs12243895`) show directionally concordant EUR and SAS associations for homocysteine and red-cell indices despite a 2.6-fold lower pan-Indian frequency of `rs1801133` (12.7% vs. 33.7% NFE) and severe EUR-to-SAS cis-LD decay at *MTHFR* (30.3% tag retention) and *TCN2* (45.2%). The apparent 3-fold attenuation of *CUBN*→homocysteine in SAS (naive *P*_het_ = 0.006) and exposure-scale difference at *MTHFR* (naive *P*_het_ = 0.009)—which warrant cautious interpretation because both ancestry tracks share outcome GWAS summary statistics, omitting the shared-outcome covariance term—cannot establish ancestry-specific biological or dietary effect modification from this independence-based comparison because of shared-outcome covariance, differing exposure scales, and distinct instrument sets [7, 9]. Moreover, *CUBN* harbours 18 rare HC pLoFs (314.7 carriers/100,000), with calibrated AN-weighted bootstrapping confirming above-null enrichment across the 6/18 callable variants (17.31× vs. null 5.31×, *P* < 0.0005), indicating genuine localized recessive B_12_-malabsorption risk (Imerslund–Gräsbeck spectrum) in endogamous communities.

### 4.4 Surveillance Gaps and Future Priorities

The absence of MCV, serum vitamin B_12_, folate, and homocysteine from the 38-trait GenomeIndia Phenotypes panel [16] represents a major national surveillance gap given India’s high burden of nutritional megaloblastic anemia. Integrating these micronutrients alongside *G6PD* X-chromosome sequencing will be essential for equitable precision laboratory medicine.

### 4.5 Strengths and Limitations

Strengths include dual-ancestry *de novo* SAS MR (Genes & Health >50,000 cohort with per-trait blood-index *N* ≈ 13,900–38,200 + Pan-UKBB), Bayesian colocalisation, 83-subpopulation GenomeIndia Wahlund modelling benchmarked against panmictic sampling nulls, and ecological phenotypic concordance. Additionally, ecological comparisons across aggregate subpopulation medians are strictly exploratory and cannot validate individual-level clinical diagnostic thresholds; multi-signal coloc.susie colocalisation [37] has been completed for EUR/SAS autosomal loci (Supplementary Table S12), while priority extensions include ancestry-matched Indian LD panels, independent non-UKB/non-GME outcome replication accounting for shared-outcome covariance [39], and linked individual-level genotype–phenotype validation relating *TMPRSS6*/*HFE*/*G6PD* genotypes directly to HbA_1c_ at comparable fasting and 2-hour glucose levels [3]. Limitations include modest SAS case counts for rare anemias and stroke (producing sparse-case exploratory estimates such as *MTHFR*→folate-deficiency anemia), partial UK Biobank sample overlap in some EUR exposure–outcome pairs (mitigated by high instrument *F*-statistics and non-UKB sensitivity instruments), absence of *G6PD* chrX calls in open-access GenomeIndia autosomes, and lack of individual-level linked genotype–phenotype access.

## 5. Conclusions

Across three clinical biochemistry modules, genetically elevated *UGT1A1* total bilirubin showed no evidence of a strong CAD effect under `cisMR-cML-DP` (OR 1.008, *P* = 0.627; *k*_invalid_ = 0) and estimator-dependent T2D estimates (DP OR 1.058, *P* = 0.133), while *UGT1A1*–cholelithiasis showed multi-signal `coloc.susie` discordance (minimum pairwise PP_H3_ = 0.999754 across 30 pairs). In Module C, *TMPRSS6* cis-MCH strongly shifted zero-UKB MAGIC HbA_1c_ without detected BIC pleiotropy (`cisMR-cML-DP` β = +0.087 HbA_1c_ % per 1-SD higher MCH, *P* = 5.45 × 10^−17^; *k*_invalid_ = 0), supporting glucose-based confirmation of non-glycaemic HbA_1c_ influences in high-prevalence Indian subpopulations. Across autosomal pLoF burdens, matched-weight empirical calibration (*B* = 2,000) confirmed genuine subpopulation stratification for callable *CUBN* (17.31×, *P* < 0.0005) and *TMPRSS6* (125.69×, *P* = 0.0060), whereas *HFE*, *UGT1A1*, *MTHFR*, and *TCN2* remained indistinguishable from finite-sample panmictic drift. Because these are aggregate summary-level analyses—and chrX *G6PD* calls and linked glucose-defined diagnoses are absent—individual-level genotype–phenotype cohorts are required before establishing numerical clinical screening thresholds or resolving *G6PD* T2D ascertainment effects.

## Declarations

### Ethics Approval and Consent to Participate

Exemption from Ethics Committee review was granted by the Institutional Ethics Committee (IEC), All India Institute of Medical Sciences (AIIMS) Kalyani (IEC Reference No.: IEC/AIIMS/Kalyani/Certificate/2026/264, dated 14 December 2026), in accordance with ICMR National Ethical Guidelines for Biomedical and Health Research Involving Human Participants (2017) [33], under which secondary analysis of anonymized public summary data is exempt from individual informed consent.

### Data and Code Availability

Non-UKB glycaemic replication summary statistics were obtained from the MAGIC Consortium (Chen et al. [38]: `GCST90002227`, `GCST90002232`, `GCST90002234`, `GCST90002244`), Genes & Health (`GCST90448601/09/11/14/18`), and FinnGen Release 13, with reference annotations from Ensembl GRCh38, gnomAD v4, and UniProtKB (CC BY 4.0). All GWAS summary statistics (Pan-UK Biobank, Genes & Health, FinnGen, GWAS Catalog), GenomeIndia 83-subpopulation allele frequencies, and GenomeIndia Phenotypes summaries (https://ibdc.dbt.gov.in/gipheno/) are publicly available. Complete reproducible R and Python analysis pipelines are publicly available on GitHub (https://github.com/atanubiochem-stack/multiancestry-mr-genomeindia-biochemistry-nutrition) and Zenodo (https://doi.org/10.5281/zenodo.25405096).

## Author Contributions

AKD (Additional Professor) conceived and supervised the study, validated clinical biochemistry interpretations, and revised the manuscript. SM (Academic Junior Resident) curated GWAS and GenomeIndia datasets, executed statistical MR, colocalisation, and Wahlund analyses, generated figures, and drafted the manuscript. Both authors approved the final manuscript.

## Declaration of Generative AI and AI-Assisted Technologies in the Writing Process

During the preparation of this manuscript, the authors used generative AI tools (Google Gemini) for language polishing and document formatting; all statistical analyses, biological interpretations, and numerical verification were performed and verified independently by the authors.

## Ethics Waiver

Exempt from Ethics Committee review by the Institutional Ethics Committee (IEC), AIIMS Kalyani (IEC Reference No.: IEC/AIIMS/Kalyani/Certificate/2026/264; dated 14 December 2026; secondary analysis of anonymized public summary-level genomic data).

---

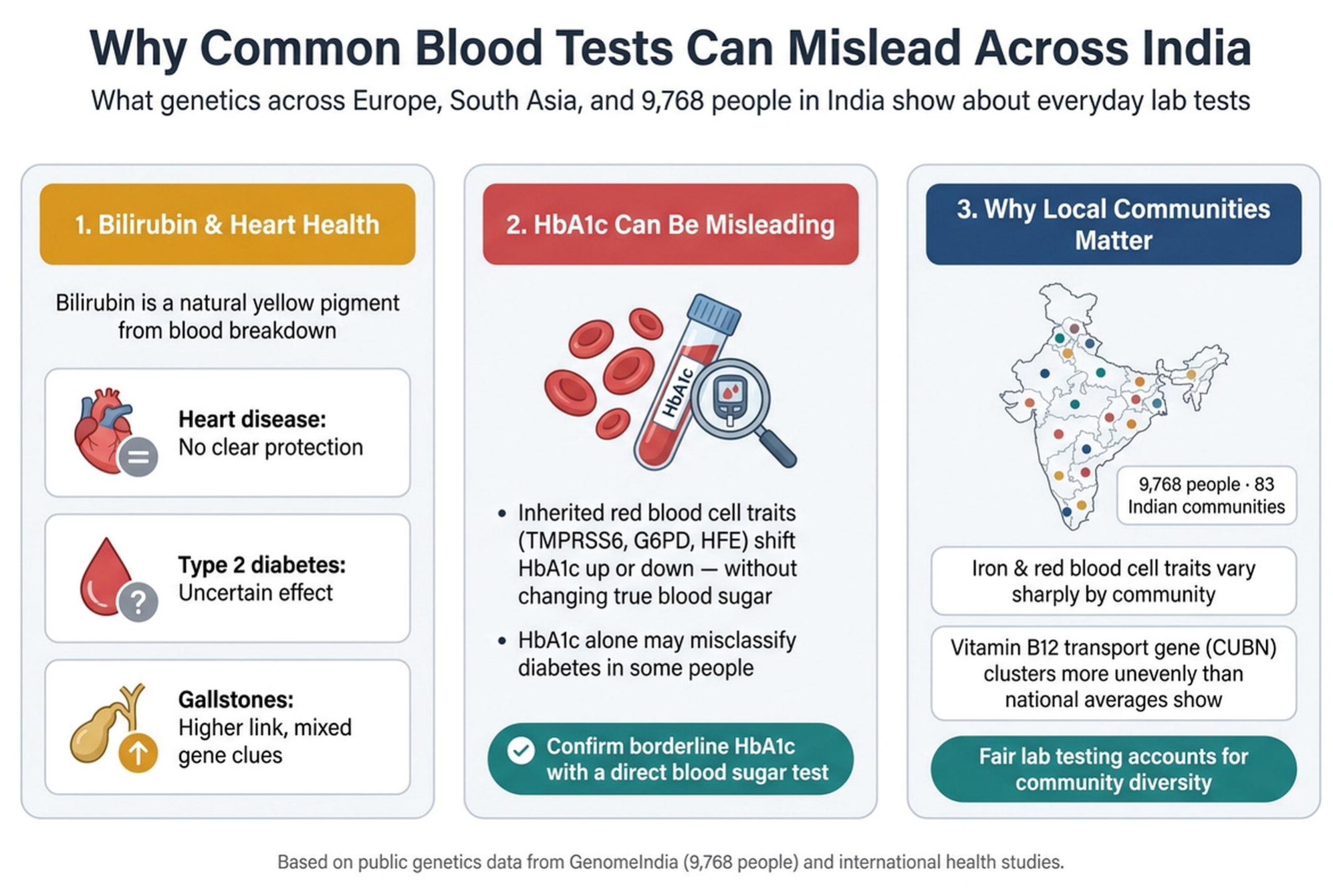

