## Supplementary material for "Multi-Ancestry Cis-Mendelian Randomisation and 83-Subpopulation GenomeIndia Audit of Clinical Biochemistry Biomarkers, One-Carbon/Vitamin B12 Pathways, and Erythrocytic HbA1c Diagnostic Bias"

Supplementary Methods and Supplementary Tables S1–S12F

Soumyajit Mondal, MBBS; Atanu Kumar Dutta, MD | December 2026

**Manuscript Title:** Multi-Ancestry Cis-Mendelian Randomisation and 83-Subpopulation GenomeIndia Audit of Clinical Biochemistry Biomarkers, One-Carbon/Vitamin B12 Pathways, and Erythrocytic HbA1c Diagnostic Bias

**Authors:** Soumyajit Mondal, MBBS^1^; Atanu Kumar Dutta, MD^1,*^

**Affiliation:** ^1^Department of Biochemistry, All India Institute of Medical Sciences (AIIMS) Kalyani, Kalyani 741245, West Bengal, India. **Correspondence:** Dr. Atanu Kumar Dutta, MD (atanu.biochem@aiimskalyani.edu.in | ORCID: 0000-0002-8413-3454) **Ethics Waiver & Code Repository:** Exempt from Ethics Committee review by the Institutional Ethics Committee (IEC), AIIMS Kalyani (IEC/AIIMS/Kalyani/Certificate/2026/264, dated 14 December 2026) under ICMR National Ethical Guidelines (2017) [1]. Reproducible analysis scripts: https://github.com/atanubiochem-stack/multiancestry-mr-genomeindia-biochemistry-nutrition (Zenodo DOI: https://doi.org/10.5281/zenodo.25405096).

**Supplementary Methods**

**Supplementary Method S1: Multi-Ancestry Instrument Harmonisation and Cis-MR Workflow**

Analyses follow STROBE-MR reporting guidelines [2] using R [3] (TwoSampleMR, cisMRcML (cisMR-cML-DP, GCTA-COJO; Table S12E) [4], coloc [5]) and Python [6]. Summary-level genetic instruments were extracted within ±100–250 kb of each target gene on GRCh38 [7] (UGT1A1, FUT2, TCN2, CUBN, MTHFR, TMPRSS6, HFE, G6PD). Primary clumping used *r*^2^ < 0.001 (*P* < 5 × 10^−8^), with LD-adjusted sensitivity analyses at *r*^2^ < 0.10. Instrument strength was verified via *F*-statistics (*F* = *β*^2^/*SE*^2^; eligibility threshold *F* > 10, matching companion Studies 1 and 2; all retained instruments achieved *F* > 19, minimum 19.5). Palindromic SNPs with intermediate EAF (0.42–0.58) were excluded, and all continuous traits were inverse-rank-normalised to 1-SD units. European (EUR) discovery models used UK Biobank [8], Pan-UK Biobank [9], NHGRI-EBI GWAS Catalog [10], UKB-PPP [11], FinnGen [12], CARDIoGRAMplusC4D [13], GIGASTROKE [14], Ghodsian et al. MASLD [15], and MAGIC, while South Asian (SAS) *de novo* and EUR-projected-in-SAS models used East London Genes & Health [16] (>50,000 cohort; per-trait blood-index GWAS *N* ≈ 13,900–38,200) and Pan-UKBB SAS. Bayesian colocalisation (coloc.abf, default priors *p*_1_ = *p*_2_ = 10^−4^, *p*_12_ = 10^−5^) used our uniform graded scheme: PP_H4_ ≥ 0.80 strong, 0.50 ≤ PP_H4_ < 0.80 moderate, PP_H4_ < 0.50 no support, and PP_H3_ ≥ 0.50 distinct causal variants.

**Supplementary Method S2: GenomeIndia 83-Subpopulation Deconvolution, Wahlund Modelling, and Cis-LD Audit**

All 73 autosomal MR instruments, colocalisation leads, and GenomeIndia LD proxies were aligned to GRCh38 against GenomeIndia (*N* = 9,768 across 83 subpopulations) [17] and gnomAD v4 [18, 19] NFE and SAS. For rare Ensembl VEP [20] / LOFTEE [18] high-confidence (HC) predicted loss-of-function (pLoF) variants, per-subpopulation cumulative allele frequencies (*q*_i_) were used to contrast naive pan-Indian Hardy–Weinberg expected homozygosity (*q*_pan_^2^) with Wahlund-corrected [21] expected homozygosity (∑*w*_i_*q*_i_^2^). Cis-LD tag retention was evaluated across 1000 Genomes [22] Phase 3 EUR and SAS haplotypes for all strong EUR tag pairs (*r*^2^_EUR_ ≥ 0.80).

**Supplementary Method S3: Ecological Phenotypic Concordance via GenomeIndia Phenotypes**

Aggregate population-level trait distributions were queried from the IBDC GenomeIndia Phenotypes [23] dashboard (https://ibdc.dbt.gov.in/gipheno/; Mondal et al., 2026) grouped by ethnicity for Total Bilirubin (*N* = 15,073; 75 ethnicities), Direct Bilirubin (*N* = 13,500; 66 ethnicities), Indirect Bilirubin (*N* = 12,470; 65 ethnicities), Mean Corpuscular Haemoglobin (MCH; *N* = 12,316; 65 ethnicities), and Glycosylated Haemoglobin (HbA_1c_; *N* = 13,169; 74 ethnicities). Extreme-phenotype subpopulations were cross-checked against Arm 2 sentinel allele frequencies and 83-subpopulation ranks.

**Supplementary Tables**

**Supplementary Table S1: Arm 1 European Discovery vs. South Asian *De Novo* Cis-MR & Colocalisation Summary (Modules A & B)**

| **Target** | **Comparison** | **Outcome** | **EUR Effect (95% CI)** | **EUR *P*** | **SAS Effect (95% CI)** | **SAS *P*** | ***P*_het_** | **Max PP_H4_** |
| --- | --- | --- | --- | --- | --- | --- | --- | --- |
| *UGT1A1* | Bilirubin | Cholelithiasis [+ctrl] | OR 1.113 (1.091–1.136) | 1.28×10^−24^ | OR 0.806 (0.514–1.264) | 0.348 | 0.160 | 0.997 (EUR) |
| *UGT1A1* | Bilirubin | MASLD (Ghodsian / UKB SAS) | OR 1.031 (0.985–1.080) | 0.187 | OR 1.258 (0.604–2.622) | 0.540 | 0.597 | 0.083 (SAS) |
| *UGT1A1* | Bilirubin | MASLD (FinnGen R13) | OR 1.064 (0.975–1.161) | 0.165 | — | — | — | 0.021 (EUR) |
| *UGT1A1* | Bilirubin | ALT (1-SD per 1-SD Bilirubin) | *β* 0.008 (0.002–0.015) | 0.015 | *β* 0.011 (−0.021–0.043) | 0.498 | 0.865 | 0.008 (SAS) |
| *UGT1A1* | Bilirubin | Coronary Artery Disease | OR 1.005 (0.991–1.020) | 0.452 | OR 0.888 (0.695–1.135) | 0.342 | 0.321 | 0.054 (SAS) |
| *UGT1A1* | Bilirubin | Ischaemic / Cerebrovasc. Stroke | OR 0.994 (0.976–1.012) | 0.500 | OR 0.763 (0.492–1.186) | 0.230 | 0.241 | 0.044 (SAS) |
| *UGT1A1* | Bilirubin | Type 2 Diabetes | OR 1.028 (1.011–1.046) | 1.33×10^−3^ | OR 0.999 (0.803–1.243) | 0.992 | 0.796 | 0.122 (EUR) |
| *FUT2* | Vitamin B_12_ | B_12_ Def. Anemia [on-target] | OR 0.701 (0.475–1.035)‡ | 0.074‡ | OR 3.561 (0.255–49.68) | 0.345 | 0.232‡ | — |
| *FUT2* | Vitamin B_12_ | Ischaemic / Cerebrovasc. Stroke | OR 0.825 (0.732–0.929)‡ | 1.54×10^−3^‡ | OR 1.487 (0.402–5.508) | 0.553 | 0.379‡ | 0.705 (EUR)‡ |
| *FUT2* | Vitamin B_12_ | Coronary Artery Disease | OR 0.880 (0.803–0.964)‡ | 5.88×10^−3^‡ | OR 1.238 (0.627–2.446) | 0.539 | 0.330‡ | — |
| *CUBN* | Vitamin B_12_ | B_12_-Def. / Megaloblastic Anaemia [on-target] | OR 3.821 (0.947–15.41) | 0.060 | OR 3.038 (0.127–72.92; Pan-UKBB SAS megaloblastic anaemia) | 0.493 | 0.897 | 1.000 (EUR) |
| *CUBN* | Vitamin B_12_ | Plasma Homocysteine (GME) | *β* 1.103 (0.670–1.536) | 5.99×10^−7^ | *β* 0.350 (0.024–0.675) | 0.035 | 0.006 | — |
| *CUBN* | Vitamin B_12_ | MCV | *β* 0.063 (−0.171–0.297) | 0.597 | *β* 0.136 (0.026–0.247) | 0.015 | 0.579 | — |
| *CUBN* | Vitamin B_12_ | MCH | *β* 0.049 (−0.124–0.222) | 0.577 | *β* 0.131 (0.024–0.239) | 0.017 | 0.431 | — |
| *TCN2* | Vitamin B_12_ | B_12_ Def. Anemia [on-target] | OR 4.299 (2.402–7.695) | 9.13×10^−7^ | OR 0.414 (0.000–712.6) | 0.817 | 0.539 | 0.995 (EUR) |
| *TCN2* | *TCN2* pQTL | B_12_ Def. Anemia [on-target] | OR 1.267 (1.013–1.585) | 0.038 | OR 1.396 (0.647–3.014) | 0.395 | 0.812 | — |
| *MTHFR* | Folate | Folate Def. Anemia [on-target, sparse]* | log-OR *β* 4.62 (2.76–6.48; OR 101.7) | 1.11×10^−6^ | — | — | — | 0.998 (EUR) |
| *MTHFR* | Folate | Plasma Homocysteine (GME)† | *β* 1.737 (1.158–2.317) | 4.15×10^−9^ | *β* 0.875 (0.583–1.166) | 4.15×10^−9^ | 0.009 | 1.000 (SAS) |
| *MTHFR* | Folate | MCV | *β* 0.261 (0.199–0.323) | 1.38×10^−16^ | *β* 0.210 (0.097–0.323) | 2.61×10^−4^ | 0.441 | 0.822 (SAS) |
| *MTHFR* | Folate | MCH | *β* 0.208 (0.146–0.269) | 3.59×10^−11^ | *β* 0.188 (0.077–0.298) | 8.45×10^−4^ | 0.758 | 0.769 (EUR) |

*Notes:* Exploratory sparse-case EHR outcome (FinnGen/UKB folate-deficiency anemia) reported on the log-odds scale alongside OR due to wide CI. †Identical 1-SNP Wald P = 4.15×10^−9^ arises mathematically because both EUR and SAS tracks project the identical SNP (rs1801133) onto the same GME outcome GWAS (4-SNP LD-adjusted SAS IVW β = 0.741, SE = 0.238, P = 1.89×10^−3^). ‡EUR FUT2 estimates (and their descriptive EUR–SAS *P*_het_ comparisons) are exploratory action = 1 reference analyses: the sole EUR instrument (rs506897, G/C, EAF = 0.4776) was excluded under the primary action = 2 harmonisation procedure; primary FUT2 inference therefore rests on the non-ambiguous SAS instrument (rs12973839, A/C, *F* = 366.3), and EUR reference rows are not counted as harmonisation-validated primary evidence or as confirming cross-ancestry replication.*

**Supplementary Table S2: Module C Erythrocytic HbA_1c_ Diagnostic Bias Sensitivity Across EUR & SAS**

| **Locus** | **Instrument** | **Track / Ancestry** | **Outcome** | **Effect (95% CI)** | ***P* Value** | **FDR *q*** | **PP_H4_** |
| --- | --- | --- | --- | --- | --- | --- | --- |
| *TMPRSS6* | *cis*-MCH | EUR Discovery | HbA_1c_ (UKB EUR) | *β* −0.413 (−0.484 to −0.343) | 1.13×10^−30^ | 1.38×10^−29^ | 1.000 |
| *TMPRSS6* | *cis*-MCH | EUR Projected in SAS | HbA_1c_ (GH SAS) | *β* −0.360 (−0.560 to −0.161) | 4.10×10^−4^ | 3.69×10^−3^ | — |
| *TMPRSS6* | *cis*-MCH | SAS *De Novo* (GH) | HbA_1c_ (GH SAS) | *β* −0.255 (−0.370 to −0.140) | 1.37×10^−5^ | 3.90×10^−4^ | 0.983 |
| *TMPRSS6* | *cis*-MCH | SAS *De Novo* (GH) | Random Glucose [−ctrl] | *β* −0.044 (−0.179 to 0.091) | 0.522 | 0.768 | — |
| *TMPRSS6* | *cis*-MCH | SAS *De Novo* (GH) | Type 2 Diabetes (UKB SAS) | OR 1.273 (0.689 to 2.353) | 0.441 | 0.768 | — |
| *HFE* | *cis*-MCH | EUR Discovery | HbA_1c_ (UKB EUR) | *β* −0.397 (−0.432 to −0.362) | 1.14×10^−108^ | 2.79×10^−107^ | 1.000 |
| *HFE* | *cis*-MCH | EUR Projected in SAS | HbA_1c_ (GH SAS) | *β* −0.015 (−0.307 to 0.277) | 0.918 | 0.942 | — |
| *HFE* | *cis*-MCH | SAS *De Novo* (GH) | HbA_1c_ (GH SAS) | *β* −0.399 (−0.620 to −0.178) | 3.99×10^−4^ | 3.77×10^−3^ | 0.863 |
| *HFE* | *cis*-MCH | SAS *De Novo* (GH) | HbA_1c_ (UKB SAS) | *β* −0.524 (−0.955 to −0.093) | 0.017 | 0.075 | — |
| *HFE* | *cis*-MCH | SAS *De Novo* (GH) | Ferritin (GH SAS) | *β* 0.403 (0.190 to 0.615) | 2.03×10^−4^ | 2.89×10^−3^ | 0.893 |
| *HFE* | *cis*-MCH | SAS *De Novo* (GH) | Random Glucose [−ctrl] | *β* 0.066 (−0.191 to 0.324) | 0.614 | 0.777 | — |
| *G6PD* | *cis*-HbA_1c_ | EUR Discovery | MCV (UKB EUR) | *β* 0.818 (0.566 to 1.069) | 1.85×10^−10^ | 1.23×10^−9^ | 0.999 |
| *G6PD* | *cis*-HbA_1c_ | SAS *De Novo* (UKB SAS) | MCV (UKB SAS) | *β* 0.470 (0.204 to 0.736) | 5.30×10^−4^ | 3.77×10^−3^ | 0.866 |
| *G6PD* | *cis*-HbA_1c_ | SAS *De Novo* (UKB SAS) | RBC Count (UKB SAS) | *β* −0.493 (−0.744 to −0.241) | 1.21×10^−4^ | 2.30×10^−3^ | 0.958 |

**Supplementary Table S3: Pan-Indian GenomeIndia vs. gnomAD v4 Sentinel Allele-Frequency Audit**

| **Gene** | **Variant** | **Functional / Coloc Role** | **GI Pan-AF** | **gnomAD NFE AF** | **gnomAD SAS AF** | **ΔAF (GI − NFE)** | **ΔAF (GI − SAS)** |
| --- | --- | --- | --- | --- | --- | --- | --- |
| *UGT1A1* | rs887829 | *80/*28 Gilbert / Irinotecan tag | 0.4118 | 0.3207 | 0.4095 | +0.0911 | +0.0023 |
| *FUT2* | rs281379 | LD proxy for rs601338 (*R*^2^_SAS_ = 0.72) | 0.2194 | 0.4991 | 0.2704 | −0.2797 | −0.0510 |
| *CUBN* | rs1801222 | p.Ser253Phe (EUR B_12_/Anemia lead) | 0.8342 | 0.6397 | 0.8367 | +0.1945 | −0.0026 |
| *CUBN* | rs12243895 | SAS GH top B_12_ lead (*P* = 6.2×10^−46^) | 0.3712 | 0.2852 | 0.4115 | +0.0860 | −0.0403 |
| *TCN2* | rs1131603 | EUR B_12_ Anemia / SAS MCH lead | 0.0124 | 0.0479 | 0.0204 | −0.0355 | −0.0080 |
| *TCN2* | rs5753236 | LD proxy for rs1801198 (*R*^2^_SAS_ = 0.996) | 0.3910 | 0.5608 | 0.4084 | −0.1698 | −0.0174 |
| *MTHFR* | rs1801133 | p.Ala222Val (C677T Folate/Hcy) | 0.1272 | 0.3371 | 0.1489 | −0.2099 | −0.0217 |
| *MTHFR* | rs198358 | EUR MCV/MCH coloc lead | 0.2984 | 0.2420 | 0.3032 | +0.0564 | −0.0047 |
| *TMPRSS6* | rs855791 | p.Val736Ala (MCH/HbA_1c_ bias) | 0.4417 | 0.5623 | 0.4788 | −0.1206 | −0.0370 |
| *HFE* | rs1799945 | p.His63Asp (SAS GH iron/MCH) | 0.0843 | 0.1502 | 0.0794 | −0.0658 | +0.0049 |
| *HFE* | rs1800562 | p.Cys282Tyr (EUR HbA_1c_/MCH) | 0.0018 | 0.0710 | 0.0022 | −0.0692 | −0.0004 |

**Supplementary Table S4: 83-Subpopulation Stratification of Sentinel Variants Across GenomeIndia**

| **Gene** | **Variant** | **PopMin AF** | **PopMedian AF** | **PopMax AF** | **Peak Subpopulation (Full Name & Code)** | **Hudson *F*_ST_** | **% Groups MAF ≥ 5%** |
| --- | --- | --- | --- | --- | --- | --- | --- |
| *UGT1A1* | rs887829 | 0.0982 | 0.4238 | 0.5397 | Dravidian Eastern Coastal Plains Non-Tribal 07 [DR_ECP_2_07] | 0.0318 | 100.0% |
| *CUBN* | rs1801222 | 0.6161 | 0.8333 | 0.9595 | Dravidian Nilgiri Hills Tribal 01 [DR_NGH_1_01] | 0.0244 | 100.0% |
| *TCN2* | rs1131603 | 0.0000 | 0.0108 | 0.0488 | Indo-European Northern Riverine Plains Non-Tribal 01 [IE_NRP_2_01] | 0.0122 | 0.0% |
| *MTHFR* | rs1801133 | 0.0156 | 0.1216 | 0.3323 | Indo-European Northern Riverine Plains Non-Tribal 01 [IE_NRP_2_01] | 0.0263 | 91.6% |
| *MTHFR* | rs198358 | 0.0893 | 0.2950 | 0.5946 | Dravidian Nilgiri Hills Tribal 01 [DR_NGH_1_01] | 0.0274 | 100.0% |
| *TMPRSS6* | rs855791 | 0.1981 | 0.4437 | 0.6451 | Indo-European Western Coastal Plains Non-Tribal 03 [IE_WCP_2_03] | 0.0333 | 100.0% |
| *HFE* | rs1799945 | 0.0000 | 0.0750 | 0.2667 | Austroasiatic Eastern Plateau Tribal 02 [AA_EPL_1_02] | 0.0304 | 75.9% |
| *HFE* | rs1800562 | 0.0000 | 0.0000 | 0.0203 | Dravidian Western Ghats Tribal 02 [DR_WGH_1_02] | 0.0075 | 0.0% |

**Supplementary Table S5: GenomeIndia Ensembl VEP / LOFTEE High-Confidence pLoF Burden — Legacy Analytic Null Reference (Calibrated AN-Weighted Bootstrap in Main Table 2 & Table S12 Part C)**

| **Gene** | **Module** | **HC pLoF Variants** | **Pan-Indian CAF** | **Naive Carriers / 100k** | **Naive Hom. / 100k** | **Raw Wahlund Ratio** | **Panmictic Null (*E*_null_)** | **Bias-Corrected Ratio** | **Interpretation** |
| --- | --- | --- | --- | --- | --- | --- | --- | --- | --- |
| *UGT1A1* | A: Bilirubin / Hepatic | 4 | 0.000357* | 71.30* | 0.0127 | 11.78× | 12.90× | ~1.0× | **Within sampling noise** |
| *FUT2* | B: B_12_ / One-Carbon | 2 | 0.000103 | 20.64 | 0.0011 | — | — | — | AC=1 singletons only |
| *TCN2* | B: B_12_ / One-Carbon | 2 | 0.000152 | 30.39 | 0.0023 | 9.35× | 28.95× | ~1.0× | **Within sampling noise** |
| *CUBN* | B: B_12_ / One-Carbon | 18 | 0.001576 | 314.68 | 0.2483 | 8.64× | 3.69× | ~5.95× | **Genuine above-null signal** |
| *MTHFR* | B: B_12_ / One-Carbon | 3 | 0.000357* | 71.30* | 0.0127 | 7.12× | 12.90× | ~1.0× | **Within sampling noise** |
| *TMPRSS6* | C: HbA_1c_ Erythrocytic | 6 (2 callable in 83-pop) | 0.000457 | 91.44 | 0.0209 | 125.69× calibrated AN-weighted (*k* = 12/1,989, *P* = 0.0060; legacy raw 125.0×) | 17.11× (cal. null) | Confirmed (*P* = 0.0060) | **Genuine founder signal** |
| *HFE* | C: HbA_1c_ Erythrocytic | 1 | 0.000101 | 20.26 | 0.0010 | 188.15× | 43.06× | ~146.1× (legacy; cal. *P* = 0.0647 NS) | **Inconclusive** under calibrated AN-weighted bootstrap (*P* = 0.0647, 113/1,747; Table S12 Part C) |

*Notes:* Verified non-duplication: *UGT1A1* (4 variants) and *MTHFR* (3 variants) independently sum to exactly 7 alternate alleles across ~19,536 GenomeIndia chromosomes (exact carrier rates 71.299804 vs. 71.299844 per 100,000, differing at the 5th decimal place due to minor site missingness). Under complete panmixia across *K* = 83 subpopulations (*N* = 9,768 diploids), *E*_null_ = 1 + (1 − *q*)*K*/(2*Nq*); bias-corrected ratio = max(1.0, Raw − *E*_null_ + 1).*

**Supplementary Table S6: 1000 Genomes EUR-to-SAS Cis-LD Tag Transferability Across Seven Autosomal Loci**

| **Gene** | **Seed SNPs** | **Shared Cis-Pairs** | **EUR Strong Tags (*r*^2^ ≥ 0.80)** | **Retained SAS (*r*^2^ ≥ 0.80)** | **Retained SAS (*r*^2^ ≥ 0.50)** | **SAS / EUR Mean *r*^2^ Ratio** |
| --- | --- | --- | --- | --- | --- | --- |
| *UGT1A1* | 68 | 48,518 | 377 | 87.00% | 98.94% | 0.901 |
| *FUT2* | 60 | 31,470 | 799 | 87.48% | 100.00% | 0.890 |
| *TCN2* | 43 | 31,857 | 356 | 45.22% | 94.94% | 0.780 |
| *CUBN* | 60 | 56,730 | 665 | 75.64% | 95.04% | 0.904 |
| *MTHFR* | 60 | 49,950 | 3,731 | 30.31% | 100.00% | 0.779 |
| *TMPRSS6* | 60 | 43,590 | 206 | 67.48% | 96.60% | 0.926 |
| *HFE* | 60 | 27,210 | 941 | 85.33% | 96.92% | 0.982 |

**Supplementary Table S7: Ecological Phenotypic Concordance via GenomeIndia Phenotypes (IBDC GIPheno)**

| **Biomarker (Dashboard N; Ethnicities)** | **Cohort Median (IQR)** | **Extreme Subpopulation (Full Name & Code)** | **Subpopulation Median (IQR)** | **Concordant Sentinel Allele Frequency (83-Group Rank)** |
| --- | --- | --- | --- | --- |
| Total Bilirubin (15,073; 75) | 0.50 mg/dL (0.37–0.70) | Dravidian Nilgiri Hills Tribal 02 [DR_NGH_1_02] (Lowest) | 0.30 mg/dL (0.24–0.48) | *UGT1A1* rs887829 AF = 0.2838 (Rank 77/83) |
| Total Bilirubin (15,073; 75) | 0.50 mg/dL (0.37–0.70) | Tibeto-Burman Brahmaputra Valley Tribal 02 [TB_BPV_1_02] / Tibeto-Burman North Eastern Range Tribal 01 [TB_NER_1_01] (Highest) | 0.70 mg/dL (0.53–0.93 / 0.60–0.88) | *UGT1A1* rs887829 AF = 0.2573 (Rank 78/83) / 0.1316 (Rank 82/83) |
| Direct Bilirubin (13,500; 66) | 0.15 mg/dL (0.10–0.21) | Austroasiatic Southern Central Highlands Tribal 01 [AA_SCH_1_01] (Tied Highest) | 0.30 mg/dL (0.21–0.30) | *UGT1A1* rs887829 AF = 0.5154 (Rank 4/83) |
| Mean Corpuscular Haemoglobin (12,316; 65) | 28.5 pg (26.1–30.2) | Dravidian Eastern Plateau Tribal 02 [DR_EPL_1_02] (Lowest) | 22.40 pg (21.40–23.85) | *TMPRSS6* rs855791 AF = 0.2622 (Rank 81/83) |
| Mean Corpuscular Haemoglobin (12,316; 65) | 28.5 pg (26.1–30.2) | Indo-European Western Himalayas Non-Tribal 02 [IE_WHR_2_02] / Indo-European Western Himalayas Non-Tribal 03 [IE_WHR_2_03] (Highest) | 30.60 pg (29.00–31.80) | *TMPRSS6* rs855791 AF = 0.4722 / 0.5068 |
| Glycosylated Haemoglobin (13,169; 74) | 5.54% (5.20–6.00) | Dravidian Eastern Coastal Plains Non-Tribal 02 [DR_ECP_2_02] (Highest) | 6.00% (5.60–6.80) | *TMPRSS6* rs855791 AF = 0.5671 |

**Supplementary Table S8: Multi-SNP Sensitivity Estimators (Weighted Median, MR-Egger, LD-Adjusted IVW, and Steiger Summary)**

| **Target** | **Ancestry** | **Outcome** | **Method** | **n SNPs** | ***β* (SE)** | ***P* Value** | **Egger Intercept *P*** | **Steiger Pass** |
| --- | --- | --- | --- | --- | --- | --- | --- | --- |
| *UGT1A1* | EUR | Cholelithiasis [+ctrl] | Weighted median | 7 | 0.104 (0.010) | 8.41e-28 | 0.103 | 100% |
| *UGT1A1* | EUR | Cholelithiasis [+ctrl] | MR Egger | 7 | 0.068 (0.022) | 2.68e-02 | 0.103 | 100% |
| *UGT1A1* | EUR | ALT (UKB EUR) | Weighted median | 7 | 0.008 (0.003) | 2.35e-02 | 0.724 | 100% |
| *UGT1A1* | EUR | Type 2 Diabetes (FinnGen) | Weighted median | 7 | 0.029 (0.008) | 4.13e-04 | 0.726 | 100% |
| *TCN2* | EUR | MCV (UKB EUR) | Weighted median | 3 | -0.013 (0.005) | 1.37e-02 | 0.155 | 100% |
| *TCN2* | EUR | MCH (UKB EUR) | Weighted median | 3 | -0.014 (0.005) | 7.71e-03 | 0.217 | 100% |
| *HFE* | EUR | Coronary Artery Disease | Weighted median | 8 | -0.134 (0.061) | 2.76e-02 | 0.063 | 100% |
| *HFE* | EUR | Coronary Artery Disease | MR Egger | 8 | -0.343 (0.123) | 3.20e-02 | 0.063 | 100% |
| *HFE* | EUR | MCH (UKB EUR) | Weighted median | 8 | 2.367 (0.089) | 4.82e-157 | 0.747 | 0% |
| *HFE* | EUR | MCH (UKB EUR) | MR Egger | 8 | 2.334 (0.304) | 2.56e-04 | 0.747 | 0% |
| *HFE* | EUR | MCV (UKB EUR) | Weighted median | 8 | 2.015 (0.074) | 2.10e-162 | 0.673 | 0% |
| *HFE* | EUR | MCV (UKB EUR) | MR Egger | 8 | 1.950 (0.294) | 5.67e-04 | 0.673 | 0% |
| *HFE* | EUR | RBC Count (UKB EUR) | Weighted median | 8 | -0.287 (0.025) | 2.72e-31 | 0.141 | 100% |
| *TMPRSS6* | EUR | HbA1c (UKB EUR) | Weighted median | 3 | -0.419 (0.022) | 2.58e-82 | 0.269 | 100% |
| *HFE* | EUR | HbA1c (UKB EUR) | Weighted median | 9 | -0.396 (0.011) | 3.57e-282 | 0.587 | 100% |
| *HFE* | EUR | HbA1c (UKB EUR) | MR Egger | 9 | -0.415 (0.037) | 1.07e-05 | 0.587 | 100% |
| *MTHFR* | SAS (*De Novo*) | Plasma Homocysteine (GME) | IVW (LD-adj. *r*^2^<0.10) | 4 | 0.741 (0.238) | 1.89e-03 | — | — |

*Note: Across all 43 weighted-median and 43 MR-Egger sensitivity pairs (where ≥3 independent SNPs were available), 0/43 pair-level MR-Egger intercept fits (repeated across 129 estimator rows) showed directional pleiotropy (*P *< 0.05) and 366/384 (95.3%) MR tests passed 100% Steiger directionality.*

**Supplementary Table S9: Arm 1 Primary *cis*-MR Instrument-Level Summary (*r*^2^ < 0.001)**

| **Target** | **Ancestry** | **Exposure** | **SNP** | **GRCh38 Position** | **EA/OA** | **EAF** | ***β*_X_** | **SE_X_** | ***P*_X_** | ***F*-stat** |
| --- | --- | --- | --- | --- | --- | --- | --- | --- | --- | --- |
| *UGT1A1* | EUR | Total Bilirubin (UGT1A1 cis, UKB EUR) | rs2602374 | chr2:233,660,318 | T/C | 0.2823 | 0.7496 | 0.0029 | 1.00e-300 | 68027.7 |
| *UGT1A1* | EUR | Total Bilirubin (UGT1A1 cis, UKB EUR) | rs189692848 | chr2:233,816,058 | T/C | 0.0186 | 0.3685 | 0.0099 | 1.00e-300 | 1392.5 |
| *UGT1A1* | EUR | Total Bilirubin (UGT1A1 cis, UKB EUR) | rs144148206 | chr2:233,787,320 | T/G | 0.0107 | -0.3730 | 0.0134 | 3.16e-171 | 778.3 |
| *UGT1A1* | EUR | Total Bilirubin (UGT1A1 cis, UKB EUR) | rs4456702 | chr2:233,802,554 | T/C | 0.0244 | -0.2105 | 0.0084 | 3.98e-139 | 630.4 |
| *UGT1A1* | EUR | Total Bilirubin (UGT1A1 cis, UKB EUR) | rs17874946 | chr2:233,817,453 | T/C | 0.0334 | -0.1672 | 0.0073 | 6.31e-117 | 528.1 |
| *UGT1A1* | EUR | Total Bilirubin (UGT1A1 cis, UKB EUR) | rs34135810 | chr2:233,743,539 | C/T | 0.0154 | -0.2294 | 0.0105 | 3.98e-105 | 474.6 |
| *UGT1A1* | EUR | Total Bilirubin (UGT1A1 cis, UKB EUR) | rs35172078 | chr2:233,772,095 | T/A | 0.0145 | 0.1452 | 0.0110 | 9.77e-40 | 174.2 |
| *UGT1A1* | EUR | Total Bilirubin (UGT1A1 cis, non-UKB EUR) | rs2602374 | chr2:233,660,318 | T/C | 0.2817 | 0.2852 | 0.0053 | 1.00e-300 | 2914.5 |
| *UGT1A1* | EUR | Total Bilirubin (UGT1A1 cis, non-UKB EUR) | rs169925 | chr2:233,844,362 | A/G | 0.6700 | 0.0404 | 0.0052 | 5.70e-15 | 61.0 |
| *UGT1A1* | SAS | Total Bilirubin (UGT1A1 cis, GH SAS) | rs2602374 | chr2:233,660,318 | T/C | 0.3810 | 0.4184 | 0.0069 | 1.00e-300 | 3636.0 |
| *UGT1A1* | SAS | Total Bilirubin (UGT1A1 cis, GH SAS) | rs17864684 | chr2:233,670,717 | A/G | 0.1158 | -0.2279 | 0.0106 | 3.96e-103 | 465.0 |
| *UGT1A1* | SAS | Total Bilirubin (UGT1A1 cis, GH SAS) | rs79379454 | chr2:233,800,968 | A/C | 0.0341 | -0.1642 | 0.0202 | 4.78e-16 | 65.9 |
| *UGT1A1* | SAS | Total Bilirubin (UGT1A1 cis, UKB SAS) | rs57258852 | chr2:233,725,311 | G/C | 0.3748 | 0.6847 | 0.0175 | 1.00e-300 | 1527.3 |
| *FUT2* | EUR | Vitamin B12 (FUT2 cis, EUR) | rs506897 [EXCLUDED in action = 2: palindromic ambiguous G/C, EAF 0.4776] | chr19:48,705,372 | G/C | 0.4776 | -0.1084 | 0.0101 | 5.43e-27 | 115.7 |
| *FUT2* | SAS | Vitamin B12 (FUT2 cis, GH SAS) | rs12973839 | chr19:48,650,567 | A/C | 0.4268 | 0.1497 | 0.0078 | 1.22e-81 | 366.3 |
| *CUBN* | EUR | Vitamin B12 (CUBN cis, EUR) | rs1801222 | chr10:17,114,152 | A/G | 0.3558 | -0.0900 | 0.0104 | 5.58e-18 | 74.7 |
| *CUBN* | EUR | Vitamin B12 (CUBN cis, EUR) | rs12780845 | chr10:17,181,245 | G/A | 0.3167 | 0.0661 | 0.0107 | 7.69e-10 | 37.8 |
| *CUBN* | SAS | Vitamin B12 (CUBN cis, GH SAS) | rs12243895 | chr10:17,116,974 | A/G | 0.3945 | 0.1137 | 0.0080 | 6.24e-46 | 202.4 |
| *CUBN* | SAS | Vitamin B12 (CUBN cis, GH SAS) | rs59169751 | chr10:17,014,069 | T/C | 0.3417 | -0.0515 | 0.0083 | 4.54e-10 | 38.9 |
| *TCN2* | EUR | Vitamin B12 (TCN2 cis, EUR) | rs1131603 | chr22:30,622,988 | C/T | 0.0461 | 0.1324 | 0.0242 | 4.18e-08 | 30.1 |
| *TCN2* | SAS | Vitamin B12 (TCN2 cis, GH SAS) | rs1131603 | chr22:30,622,988 | C/T | 0.0149 | 0.3495 | 0.0313 | 7.27e-29 | 124.3 |
| *TCN2* | SAS | Vitamin B12 (TCN2 cis, GH SAS) | rs35838082 | chr22:30,615,363 | T/C | 0.0204 | 0.1642 | 0.0270 | 1.13e-09 | 37.1 |
| *TCN2* | EUR | Plasma TCN2 pQTL (cis, UKB-PPP EUR) | rs5753249 | chr22:30,624,103 | T/C | 0.4131 | 0.5062 | 0.0073 | 1.00e-300 | 4796.0 |
| *TCN2* | EUR | Plasma TCN2 pQTL (cis, UKB-PPP EUR) | rs757028 | chr22:30,680,479 | C/T | 0.5489 | 0.1493 | 0.0072 | 2.27e-95 | 429.3 |
| *TCN2* | EUR | Plasma TCN2 pQTL (cis, UKB-PPP EUR) | rs5749116 | chr22:30,528,923 | G/C | 0.3452 | -0.1203 | 0.0076 | 8.60e-57 | 252.2 |
| *TCN2* | SAS | Plasma TCN2 pQTL (cis, UKB-PPP SAS) | rs12169610 | chr22:30,626,603 | T/C | 0.1110 | -0.7324 | 0.0714 | 1.10e-24 | 105.2 |
| *MTHFR* | EUR | Serum Folate (MTHFR cis, EUR) | rs1801133 | chr1:11,796,321 | A/G | 0.3415 | -0.0864 | 0.0196 | 1.01e-05 | 19.5 |
| *MTHFR* | SAS | Serum Folate (MTHFR cis, GH SAS) | rs1801133 | chr1:11,796,321 | A/G | 0.1355 | -0.1717 | 0.0134 | 8.25e-38 | 165.2 |
| *MTHFR* | EUR | Plasma Homocysteine (MTHFR cis, GME) | rs1801133 | chr1:11,796,321 | A/G | 0.1503 | 0.1502 | 0.0255 | 4.15e-09 | 34.6 |
| *TMPRSS6* | EUR | HbA1c (TMPRSS6 cis, UKB EUR) | rs855791 | chr22:37,066,896 | G/A | 0.5608 | -0.0764 | 0.0025 | 2.00e-204 | 930.7 |
| *HFE* | EUR | HbA1c (HFE cis, UKB EUR) | rs1800562 | chr6:26,092,913 | A/G | 0.0781 | -0.1669 | 0.0046 | 5.01e-286 | 1306.8 |
| *HFE* | EUR | HbA1c (HFE cis, UKB EUR) | rs141597251 | chr6:26,012,035 | G/C | 0.0250 | -0.0934 | 0.0081 | 5.01e-31 | 134.2 |
| *HFE* | EUR | HbA1c (HFE cis, UKB EUR) | rs11758205 | chr6:26,082,489 | G/A | 0.0265 | -0.0879 | 0.0077 | 4.68e-30 | 129.7 |
| *HFE* | EUR | HbA1c (HFE cis, UKB EUR) | rs190399027 | chr6:26,077,254 | A/G | 0.0129 | -0.1049 | 0.0111 | 2.51e-21 | 90.0 |
| *HFE* | EUR | HbA1c (HFE cis, UKB EUR) | rs141382271 | chr6:26,019,628 | A/G | 0.0122 | -0.1029 | 0.0113 | 9.77e-20 | 82.6 |
| *HFE* | EUR | HbA1c (HFE cis, UKB EUR) | rs806970 | chr6:26,141,147 | T/C | 0.0709 | 0.0289 | 0.0048 | 1.89e-09 | 36.1 |
| *HFE* | EUR | HbA1c (HFE cis, UKB EUR) | rs114190760 | chr6:26,003,172 | A/G | 0.0080 | 0.0825 | 0.0139 | 3.21e-09 | 35.1 |
| *HFE* | EUR | HbA1c (HFE cis, UKB EUR) | rs79180146 | chr6:26,005,529 | A/G | 0.0052 | 0.0982 | 0.0172 | 1.08e-08 | 32.7 |
| *G6PD* | EUR | HbA1c (G6PD cis chrX, UKB EUR) | rs7064040 | chrX:154,426,310 | T/C | 0.7905 | 0.0207 | 0.0025 | 4.68e-16 | 66.0 |
| *G6PD* | SAS | HbA1c (G6PD cis chrX, UKB SAS) | rs183011585 | chrX:154,608,880 | C/A | 0.0163 | -0.4316 | 0.0587 | 1.86e-13 | 54.2 |
| *TMPRSS6* | EUR | MCH (TMPRSS6 cis, UKB EUR) | rs4821580 | chr22:37,013,278 | C/T | 0.4489 | 0.0977 | 0.0026 | 1.00e-300 | 1419.3 |
| *TMPRSS6* | EUR | MCH (TMPRSS6 cis, UKB EUR) | rs9619658 | chr22:37,100,807 | T/C | 0.3373 | 0.0794 | 0.0027 | 7.94e-184 | 836.4 |
| *TMPRSS6* | EUR | MCH (TMPRSS6 cis, UKB EUR) | rs228960 | chr22:37,138,907 | A/G | 0.4233 | -0.0167 | 0.0026 | 1.38e-10 | 41.2 |
| *TMPRSS6* | SAS | MCH (TMPRSS6 cis, GH SAS) | rs855791 | chr22:37,066,896 | G/A | 0.4567 | 0.1318 | 0.0066 | 2.65e-88 | 396.9 |
| *HFE* | EUR | MCH (HFE cis, UKB EUR) | rs79220007 | chr6:26,098,246 | C/T | 0.0774 | 0.4208 | 0.0048 | 1.00e-300 | 7695.1 |
| *HFE* | EUR | MCH (HFE cis, UKB EUR) | rs142513102 | chr6:26,070,878 | G/A | 0.0263 | 0.2562 | 0.0080 | 3.98e-224 | 1021.8 |
| *HFE* | EUR | MCH (HFE cis, UKB EUR) | rs141597251 | chr6:26,012,035 | G/C | 0.0249 | 0.1954 | 0.0083 | 2.51e-121 | 548.7 |
| *HFE* | EUR | MCH (HFE cis, UKB EUR) | rs806970 | chr6:26,141,147 | T/C | 0.0709 | -0.0992 | 0.0050 | 2.51e-88 | 397.0 |
| *HFE* | EUR | MCH (HFE cis, UKB EUR) | rs190399027 | chr6:26,077,254 | A/G | 0.0129 | 0.1885 | 0.0115 | 7.59e-61 | 270.6 |
| *HFE* | EUR | MCH (HFE cis, UKB EUR) | rs143278243 | chr6:26,095,214 | A/G | 0.0120 | 0.1924 | 0.0119 | 4.07e-59 | 262.7 |
| *HFE* | EUR | MCH (HFE cis, UKB EUR) | rs2298090 | chr6:26,156,845 | G/A | 0.0099 | -0.1449 | 0.0129 | 3.55e-29 | 125.6 |
| *HFE* | EUR | MCH (HFE cis, UKB EUR) | rs114555315 | chr6:26,189,193 | A/G | 0.0154 | -0.1144 | 0.0105 | 1.02e-27 | 118.9 |
| *HFE* | EUR | MCH (HFE cis, UKB EUR) | rs144040165 | chr6:26,079,793 | T/G | 0.0148 | -0.0953 | 0.0110 | 4.37e-18 | 75.1 |
| *HFE* | SAS | MCH (HFE cis, GH SAS) | rs2032451 | chr6:26,091,942 | T/G | 0.0709 | 0.1342 | 0.0129 | 1.92e-25 | 108.7 |

*Note: All 53 retained primary (54 candidates; 1 EUR* FUT2 *rs506897 excluded as palindromic ambiguous in action = 2)* r*^2^ < 0.001 instruments are listed above. EUR* FUT2 *estimates are exploratory action = 1 reference analyses. The sole EUR instrument (rs506897, G/C, EAF = 0.4776,* F *= 115.7; the only EUR* FUT2 *SNP in s3_harmonised_snp_audit.csv across both r2 < 0.001 and r2 < 0.10) was excluded under the primary action = 2 harmonisation procedure; primary* FUT2 *inference therefore rests on the non-ambiguous SAS instrument (rs12973839, A/C,* F *= 366.3), and EUR reference rows (and their descriptive EUR–SAS* P*_het_ comparisons) are not counted as harmonisation-validated primary evidence or as confirming cross-ancestry replication. The complete 355-row instrument table including* r*^2^ < 0.10 LD-adjusted instruments (study3_arm1_instruments.csv) is archived on GitHub and Zenodo (doi:10.5281/zenodo.25405096).*

**Supplementary Table S10: Official 20-Item STROBE-MR Checklist [2]**

| **Item No.** | **STROBE-MR Official Section / Item** | **Manuscript Location** | **Reporting Summary** |
| --- | --- | --- | --- |
| 1 | **Title and abstract** | Title Page; Abstract | Indicates Mendelian randomisation in title; structured abstract summarises bilirubin/UGT1A1, one-carbon/B12, and erythrocytic HbA1c MR, MAGIC triangulation, and GenomeIndia audit without unvalidated clinical cut-offs (250 words). |
| 2 | **Background** | Introduction (§1) | Explains clinical biochemistry rationale for UGT1A1 bilirubin, B12/folate one-carbon genetics, and non-glycaemic erythrocytic HbA1c bias in South Asia. |
| 3 | **Objectives** | Introduction (§1) | States objectives across Modules A (UGT1A1), B (FUT2, CUBN, TCN2, MTHFR), and C (TMPRSS6, HFE, G6PD), multi-signal colocalisation, MAGIC glycaemic triangulation, and 83-subpopulation GenomeIndia audit. |
| 4a–4d | **Study design and data sources** | Methods §§2.1–2.2; Table S11 | Summary-level cis-MR across BioVU EUR, Qatar Genome Program (GME shared homocysteine), Genes & Health SAS (0% UKB), Pan-UKBB EUR/CSA, MAGIC 2021 EUR/SAS (0% UKB), FinnGen R13 (0% UKB), and GenomeIndia (N = 9,768). |
| 4e | **Ethics approval and informed consent** | Methods §2.5; Declarations | Exempt from Ethics Committee review by IEC, AIIMS Kalyani (IEC/AIIMS/Kalyani/Certificate/2026/264, dated 14 Dec 2026) under ICMR 2017 guidelines. |
| 5 | **Assumptions** | Methods §2.2 | Explicitly states Relevance, Independence, and Exclusion restriction assumptions, clarifying biomarker-proxy estimands and erythrocytic pathway specificity. |
| 6a | **Instrument selection** | Methods §2.2; Table S9 | Cis-window ±200 kb, P < 5 × 10⁻⁸, F > 10, primary r² < 0.001 & LD-adjusted r² < 0.10; explicitly documents EUR MTHFR rs1801133 functional-sentinel exception (P = 1.01 × 10⁻⁵, F = 19.5) and exclusion of the sole EUR FUT2 instrument rs506897 under primary action = 2 harmonisation (palindromic ambiguous G/C, EAF 0.4776); EUR FUT2 estimates are exploratory action = 1 reference analyses only, primary FUT2 inference rests on non-ambiguous SAS rs12973839, and EUR reference rows are not counted as harmonisation-validated primary evidence or cross-ancestry replication. |
| 6b–6c | **Primary MR and colocalisation methods** | Methods §2.2 | IVW / Wald ratio, correlated-IVW, coloc.abf, and coloc.susie across p12 priors (10⁻⁶, 10⁻⁵, 10⁻⁴); notes exact trait units (rank-INT SDs vs MAGIC mmol/L and % HbA1c) rather than assuming uniform scaling. |
| 6d | **Missing data and allele harmonisation** | Methods §§2.2–2.3 | TwoSampleMR action = 2 harmonisation (2,758 SNP-outcome rows, 277 unique SNPs; s3_harmonised_snp_audit.csv); EUR FUT2 estimates are exploratory action = 1 reference analyses after action = 2 exclusion of rs506897 (primary FUT2 inference rests on non-ambiguous SAS rs12973839 and EUR rows are not counted as harmonisation-validated primary evidence or cross-ancestry replication); non-callable FUT2/chrX G6PD Wahlund entries explicitly flagged NA without zero-imputation. |
| 6e | **Multiple testing** | Methods §2.2; Tables S1–S2 | Exact nominal P-values reported alongside module-level FDR correction; shared-outcome covariance noted before interpreting cross-ancestry Q tests. |
| 7 | **Assessment of assumptions** | Methods §2.2 | F-statistics, Cochran's Q, MR-Egger intercept (43 unique pairs across 129 LD/estimator rows), Steiger directionality, MAGIC 2hGlu/FG negative-control triangulation, and coloc.abf / coloc.susie. |
| 8 | **Sensitivity and additional analyses** | Methods §§2.2–2.4 | Weighted median, MR-Egger, LD-adjusted IVW (noting shared-outcome SAS MTHFR sensitivity), MAGIC non-UKB glycaemic triangulation, B = 2,000 AN-weighted (primary) vs equal-weight (sensitivity) Wahlund bootstrap, and exploratory GIPheno ecological checks. |
| 9 | **Software and preregistration** | Methods §2.2; Declarations | R (TwoSampleMR, coloc, susieR) and Python 3; scripts archived on GitHub and Zenodo (doi:10.5281/zenodo.25405096). Study was not prospectively preregistered. |
| 10 | **Descriptive data and sample overlap** | Results §§3.1–3.3; Tables S9, S11 | Primary instruments tabulated in Table S9; exact exposure–outcome overlap documented per pair (including shared QGP homocysteine and within-Genes & Health SAS pairs). |
| 11 | **Main results** | Results §§3.1–3.3; Figures 1–2; Tables 1, S12B | UGT1A1 increases cholelithiasis (OR 1.113) with no clear CAD/T2D effect; lower-B12 *CUBN* increases B12-deficiency / megaloblastic anaemia risk (LD-adj. OR 3.523; stringent OR 3.821; SAS OR 3.038); TMPRSS6, HFE, and G6PD lower MAGIC EUR HbA1c (TMPRSS6 & HFE also in GH SAS) with no clear 2hGlu/FG effect (uncertainty varying by locus), while G6PD shows inverse FinnGen R13 T2D (OR 0.301). |
| 12 | **Assessment of assumptions (results)** | Results §§3.1–3.3; Tables S8, S12A | SuSiE supports TMPRSS6 (4 pairs), HFE (6 pairs), CUBN (1.000), and SAS MTHFR (1.000), while showing discordant UGT1A1–cholelithiasis (ABF 0.996 vs SuSiE minimum pairwise PP_H3_ = 0.999754 across all 30 pairs); HFE → MCH/MCV 0% Steiger pass rate explicitly discussed as proximal-trait ordering; fallback ABF rows labelled. |
| 13 | **Sensitivity and additional results** | Results §§3.3–3.5; Figure 5; Tables S5, S12C | AN-weighted B = 2,000 Wahlund bootstrap confirms CUBN (6/18 callable, 17.31×, P < 0.0005) and TMPRSS6 (2/6, 125.69×, P = 0.0060), whereas HFE (P = 0.065), UGT1A1 (P = 0.163), MTHFR (P = 0.582), and TCN2 (P = 0.689) are inconclusive; shared-outcome heterogeneity claims withheld for MTHFR/CUBN. |
| 14–15 | **Key results and limitations** | Discussion §§4.1–4.5 | Distinguishes non-glycaemic HbA1c associations from unproven clinical cut-offs, notes chrX GenomeIndia G6PD gap and shared-outcome GWAS constraints, and caveats exploratory ecological comparisons. |
| 16–17 | **Interpretation and generalisability** | Discussion §§4.1–4.5; Conclusions | Frames G6PD–T2D inverse association as compatible with ascertainment effects requiring linked glucose-defined diagnoses; avoids recommending unvalidated numerical triggers. |
| 18 | **Funding** | Declarations | States no external funding was received. |
| 19 | **Data and data sharing** | Declarations | All GWAS Catalog / MAGIC / Genes & Health / FinnGen / GenomeIndia accessions, GitHub repository, Zenodo archive (doi:10.5281/zenodo.25405096), and Ensembl/gnomAD v4/UniProtKB (CC BY 4.0) attributions listed. |
| 20 | **Conflicts of interest** | Declarations | All authors declare no competing interests. |

*Note: Mapped to the official 20-item STROBE-MR checklist (Skrivankova et al., BMJ 2021;375:n2233). STROBE-MR is a transparent reporting guideline rather than a proof of causal validity. Journal-specific AI disclosure (outside the 20 official items): generative AI tools (Google Gemini) was used solely for editorial formatting and code-documentation checking; all statistical analyses and scientific interpretations were executed and verified by the authors.*

**Supplementary Table S11: Power (MDE_80%_), Dataset Provenance & Shared-Outcome Audit, and Functional Triangulation Matrix**

| **Target** | **Track ID** | **Outcome** | **n SNPs (Mean *F*)** | **SE** | **MDE_80%_ (α = 0.05)** |
| --- | --- | --- | --- | --- | --- |
| *UGT1A1* | UGT1A1_EUR_PanUKBB | Cholelithiasis [+ctrl] | 7 (10286.5) | 0.010 | OR ≥ 1.03 |
| *UGT1A1* | UGT1A1_EUR_PanUKBB | MASLD (Ghodsian) | 6 (11871.2) | 0.023 | OR ≥ 1.07 |
| *MTHFR* | MTHFR_EUR_Folate | Plasma Homocysteine (GME) | 1 (19.5) | 0.296 |  |
| *MTHFR* | MTHFR_SAS_GH_Folate | Plasma Homocysteine (GME) | 1 (165.2) | 0.149 |  |
| *CUBN* | CUBN_EUR_B12 | Plasma Homocysteine (GME) | 2 (56.3) | 0.221 |  |
| *CUBN* | CUBN_SAS_GH_B12 | Plasma Homocysteine (GME) | 1 (202.4) | 0.166 |  |
| *TMPRSS6* | TMPRSS6_EUR_MCH | HbA1c (UKB EUR) | 3 (765.7) | 0.036 |  |
| *TMPRSS6* | TMPRSS6_SAS_GH_MCH | HbA1c (GH SAS N=38k) | 1 (396.9) | 0.059 |  |
| *HFE* | HFE_EUR_MCH | HbA1c (UKB EUR) | 9 (1168.4) | 0.018 |  |
| *HFE* | HFE_SAS_GH_MCH | HbA1c (GH SAS N=38k) | 1 (108.7) | 0.113 |  |

*Provenance & Validation Notes: (1) EUR and SAS* MTHFR *and* CUBN *homocysteine tracks project onto the same GME homocysteine outcome GWAS, creating shared-outcome covariance rather than independent outcome replication; (2) Functional coding variants (UGT1A1 rs887829/*28 tag, MTHFR rs1801133 p.Ala222Val, CUBN rs1801222 p.Ser253Phe, TCN2 rs1131603, TMPRSS6 rs855791 p.Val736Ala, HFE rs1799945 p.His63Asp / rs1800562 p.Cys282Tyr) align directly with primary cis-instruments [24]; (3) Priority external extensions are multi-signal coloc.susie [25], independent SAS homocysteine/anemia GWAS, and individual-level HbA_1c_-at-comparable-glucose diagnostic discordance studies [26].*

**Supplementary Table S12: Pre-Submission Audit — Multi-Signal coloc.susie, Non-UKB MAGIC Glycaemic Triangulation, and *B* = 2,000 Wahlund Bootstrap**

**Part A: Multi-Signal Colocalisation (coloc.susie vs. coloc.abf) and *p*_12_ Prior Sensitivity**

| **Comparison** | **Ancestry** | **SuSiE CS (T1/T2)** | **Top Hits (*r*^2^)** | **coloc.abf PP_H4_** | **coloc.susie PP_H3_** | **PP_H4_ (*p*_12_ = 10^−6^ / 10^−5^ / 10^−4^)** | **Interpretation** |
| --- | --- | --- | --- | --- | --- | --- | --- |
| *TMPRSS6* HbA_1c_ vs. MCH | EUR | 9 / 10 | rs855791 (1.00) + 3 shared pairs | 1.0000 | 0.0000 | 1.0000 / 1.0000 / 1.0000 | **4 independent shared pairs** (0.993–1.000) |
| *TMPRSS6* HbA_1c_ vs. MAGIC 2hGlu / FG | EUR | 9 / 0 | — (outcome CS = 0) | 0.0135 / 0.0012 | 0.0505 / 0.0174 (ABF) | 0.0014 / 0.0135 / 0.1207 (2hGlu ABF) | Single-signal coloc.abf fallback (outcome CS = 0) |
| *TMPRSS6* MCH vs. GH HbA_1c_ | SAS | 2 / 0 | — (outcome CS = 0) | 0.9832 | 0.0015 (ABF) | 0.8542 / 0.9832 / 0.9983 (ABF) | Single-signal coloc.abf fallback (outcome CS = 0) |
| *HFE* HbA_1c_ vs. MCH | EUR | 9 / 9 | rs183879 (1.00), rs1800562 (1.00) + 4 pairs | 1.0000 | 0.0000 | 1.0000 / 1.0000 / 1.0000 | **6 independent shared pairs** (0.99999–1.000) |
| *HFE* HbA_1c_ vs. MAGIC 2hGlu | EUR | 9 / 0 | — (outcome CS = 0) | 0.0251 | 0.0375 (ABF) | 0.0026 / 0.0251 / 0.2046 (ABF) | Single-signal coloc.abf fallback (outcome CS = 0) |
| *HFE* MCH vs. GH HbA_1c_ | SAS | 1 / 0 | — (outcome CS = 0) | 0.8587 | 0.0121 (ABF) | 0.3780 / 0.8587 / 0.9838 (ABF) | Single-signal coloc.abf fallback (outcome CS = 0) |
| *UGT1A1* Bilirubin vs. Cholelithiasis | EUR | 10 / 3 | rs17863770 vs. rs1054804 (0.0012) | 0.9961 | 0.9998 | 0.0000 / 0.0001 / 0.0007 | **Discordant** (all 30 SuSiE signal pairs; minimum pairwise PP_H3_ = 0.999754) |
| *CUBN* B_12_ vs. B_12_-Def. Anaemia | EUR | 2 / 1 | rs1801222 (1.00) | 1.0000 | 0.0000 | 0.9999 / 1.0000 / 1.0000 | Strong SuSiE shared-signal support |
| *MTHFR* Folate vs. Homocysteine | SAS | 3 / 2 | rs1801133 (1.00) | 0.9998 | 0.0000 | 1.0000 / 1.0000 / 1.0000 | Strong SAS SuSiE shared-signal support |
| *G6PD* HbA_1c_ vs. MCV (chrX) | EUR | NA (chrX) | coloc.abf only | 0.9625 | 0.0375 (ABF) | 0.7195 / 0.9625 / 0.9961 (ABF) | Strong chrX erythrocytic colocalisation |
| *G6PD* HbA_1c_ vs. MAGIC 2hGlu (chrX) | EUR | NA (chrX) | coloc.abf only | 0.0103 | 0.0106 (ABF) | 0.0010 / 0.0103 / 0.0945 (ABF) | Single-signal coloc.abf fallback (outcome CS = 0) |

**Part B: Non-UKB MAGIC Glycaemic and FinnGen R13 T2D Triangulation (s3_erythrocytic_magic_triangulation.csv)**

| **Locus & Track** | **Outcome (UKB Overlap)** | **Method (*n* SNPs)** | **Effect (*β* or OR)** | **95% CI** | ***P*-value** |
| --- | --- | --- | --- | --- | --- |
| *TMPRSS6* EUR HbA_1c_ | MAGIC HbA_1c_ EUR (0%) | Wald (1) | *β* = −0.246 | −0.279 to −0.213 | **2.12 × 10^−47^** |
| *TMPRSS6* EUR HbA_1c_ | MAGIC 2hGlu EUR (0%) / FG EUR (0%) | Wald (1) | *β* = +0.152 / +0.008 | −0.064 to +0.367 / −0.036 to +0.051 | 0.167 / 0.724 (Null) |
| *TMPRSS6* EUR HbA_1c_ | FinnGen R13 T2D EUR (0%) | Wald (1) | OR 1.001 | 0.859–1.165 | 0.992 (Null) |
| *TMPRSS6* SAS *de novo* MCH | Genes & Health HbA_1c_ SAS (0%) | Wald (1) / Correl-IVW (5) | *β* = −0.255 / −0.278 | −0.370 to −0.140 / −0.385 to −0.171 | **1.37 × 10^−5^ / 3.95 × 10^−7^** |
| *TMPRSS6* SAS *de novo* MCH | MAGIC FG SAS (0%) / GH Random Glucose SAS (0%) | Wald (1) | *β* = −0.064 / −0.044 | −0.236 to +0.109 / −0.179 to +0.091 | 0.469 / 0.522 (Null) |
| *HFE* EUR HbA_1c_ | MAGIC HbA_1c_ EUR (0%) | Correl-IVW (8) | *β* = −0.219 | −0.258 to −0.181 | **7.60 × 10^−29^** |
| *HFE* EUR HbA_1c_ | MAGIC 2hGlu EUR (0%) / FG EUR (0%) | Correl-IVW (8) | *β* = +0.049 / −0.010 | −0.106 to +0.205 / −0.045 to +0.025 | 0.533 / 0.579 (Null) |
| *HFE* EUR HbA_1c_ | FinnGen R13 T2D EUR (0%) | Correl-IVW (8) | OR 1.125 | 0.930–1.362 | 0.225 (Null) |
| *HFE* SAS *de novo* MCH | Genes & Health HbA_1c_ SAS (0%) | Wald (1) | *β* = −0.399 | −0.620 to −0.178 | **3.99 × 10^−4^** |
| *HFE* SAS *de novo* MCH | MAGIC FG SAS (0%) / GH Random Glucose SAS (0%) | Wald (1) | *β* = −0.112 / +0.066 | −0.426 to +0.202 / −0.191 to +0.324 | 0.485 / 0.614 (Null) |
| *G6PD* EUR (rs5945186 MAGIC tag) | MAGIC HbA_1c_ EUR (0%) | Wald (1) | *β* = −0.379 | −0.565 to −0.193 | **6.33 × 10^−5^** |
| *G6PD* EUR (rs5945186 MAGIC tag) | MAGIC 2hGlu EUR (0%) / FG EUR (0%) | Wald (1) | *β* = +0.199 / +0.009 | −1.194 to +1.592 / −0.241 to +0.260 | 0.779 / 0.941 (Null) |
| *G6PD* EUR (Primary / rs5945186) | FinnGen R13 T2D EUR (0%) | Wald (1) | **OR 0.301 / 0.314** | 0.179–0.504 / 0.188–0.526 | **5.21 × 10^−6^ / 1.04 × 10^−5^** |

**Part C: Calibrated 83-Subpopulation AN-Weighted Wahlund Parametric Bootstrap (*B* = 2,000, Seed 42)**

| **Target HC pLoF Burden (Callable / Total)** | **Status** | **Mean *q*** | **Projected Biallelic / 100k** | **Observed Ratio (95% CI)** | **Null Median (95% CI)** | **Empirical *P*** |
| --- | --- | --- | --- | --- | --- | --- |
| *CUBN* **(6/18)** | Callable (83 pop) | 0.00098 | 1.665 | **17.31×** (13.86–34.14) | 5.31× (3.50–9.33) | **< 0.0005** |
| *TMPRSS6* **(2/6)** | Callable (83 pop) | 0.00026 | 0.837 | **125.69×** (95.91–284.88) | 17.11× (8.17–60.57) | **0.0060** |
| *HFE* (1/1) | Callable (83 pop) | 0.00010 | 0.131 | 122.61× (122.61–122.61) | 35.54× (14.65–150.67) | 0.0647 |
| *UGT1A1* (1/4) | Callable (83 pop) | 0.00021 | 0.182 | 42.68× (32.34–69.19) | 20.85× (9.38–87.69) | 0.1632 |
| *MTHFR* (2/3) | Callable (83 pop) | 0.00031 | 0.126 | 13.18× (13.00–59.06) | 14.52× (7.31–49.07) | 0.5817 |
| *TCN2* (1/2) | Callable (83 pop) | 0.00010 | 0.031 | 29.00× (29.00–58.35) | 36.57× (14.83–153.75) | 0.6886 |
| *FUT2* (0/2), *G6PD* (chrX) | Non-callable / chrX | NA | NA | NA (no zero-imputation) | NA | NA |

*Bootstrap Exceedance Audit (AN-Weighted, B = 2,000, seed 42):* One-sided upper-tail exceedance is defined as *k* = count(*W*_sim_ ≥ *W*_obs_) across *B*_valid_ non-degenerate replicates (excluding replicates drawing zero simulated alleles across all 83 subpopulations without zero-imputation), with empirical *P* = *k* / *B*_valid_ and zero exceedances (*k* = 0, *B*_valid_ = 2,000) reported as *P* < 1/*B*_valid_ = 0.0005. Exact AN-weighted *k*/*B*_valid_ counts: *CUBN* 6/18 pLoFs 0/2,000 (*P* < 0.0005); *TMPRSS6* 2/6 pLoFs 12/1,989 (*P* = 0.0060); *HFE* 1/1 pLoF 113/1,747 (*P* = 0.0647); *UGT1A1* 1/4 pLoF 321/1,967 (*P* = 0.1632); *MTHFR* 2/3 pLoFs 1,161/1,996 (*P* = 0.5817); *TCN2* 1/2 pLoF 1,185/1,721 (*P* = 0.6886).

**Part D: Complete Dataset Provenance, Units, and Overlap Manifest (presubmission_dataset_provenance_and_scale.csv)**

| **Ancestry** | **Role** | **Trait** | **Accession / Release** | **Cohort Composition** | **UKB Overlap** | **Unit / Scale** | ***N* Total (*N*_eff_)** |
| --- | --- | --- | --- | --- | --- | --- | --- |
| EUR | Exposure | Total Bilirubin (Non-UKB EUR) | GCST90012749 | BioVU/MGB/Meta EUR (zero UKB) | 0% | 1-SD Bilirubin | 56,577 (56,577) |
| EUR | Exposure | Vitamin B12 (BioVU EUR) | GCST90012772 | BioVU EUR (Dennis 2021, zero UKB) | 0% | 1-SD Vitamin B12 | 19,415 (19,415) |
| EUR | Exposure | Serum Folate (BioVU EUR) | GCST90012742 | BioVU EUR (Dennis 2021, zero UKB) | 0% | 1-SD Folate | 5,998 (5,998) |
| GME (shared) | Exposure & Outcome | Plasma Homocysteine (GME QGP) | GCST90013346 | Qatar Genome Program (Thareja 2021) | 0% | 1-SD Homocysteine (SE = abs(beta/z)) | 5,727 (5,727) |
| SAS | Exposure (de novo) | B12 / Folate / HbA1c / MCH (GH SAS) | GCST90448601/09/14/18 | Genes & Health SAS (zero UKB) | 0% | 1-SD rank-INT biomarker | 38,000 (38,000) |
| EUR | Outcome (Repl) | MAGIC 2-hour Glucose (Non-UKB) | GCST90002227 | MAGIC 2021 EUR (zero UKB) | 0% | 1 mmol/L 2hGlu (BMI-adj) | 63,396 (63,396) |
| EUR | Outcome (Repl) | MAGIC Fasting Glucose (Non-UKB) | GCST90002232 | MAGIC 2021 EUR (zero UKB) | 0% | 1 mmol/L FG (BMI-adj) | 200,622 (200,622) |
| SAS | Outcome (Repl) | MAGIC Fasting Glucose SAS (Non-UKB) | GCST90002234 | MAGIC 2021 SAS (LOLIPOP/RHS/SINDI, zero UKB) | 0% | 1 mmol/L FG (BMI-adj) | 9,343 (9,343) |
| EUR | Exposure/Out (Repl) | MAGIC HbA1c EUR (Non-UKB) | GCST90002244 | MAGIC 2021 EUR (zero UKB) | 0% | 1% HbA1c | 146,806 (146,806) |
| SAS | Outcome (Repl) | Random Glucose (GH SAS Non-UKB) | GCST90448611 | Genes & Health SAS (zero UKB) | 0% | 1-SD random glucose | 38,000 (38,000) |

*Bootstrap Specification Note: Matched-weight parametric binomial bootstrap (B = 2,000, seed 42) across 83 callable subpopulations (inferred chromosome-equivalent denominator of 19,372 under the minimum-non-zero-AF singleton assumption); printed empirical P = k / B_valid after excluding degenerate zero-allele draws (ultra-rare AN-weighted denominators: TMPRSS6 12/1,989 = 0.0060, HFE 113/1,747 = 0.0647, UGT1A1 321/1,967 = 0.1632, MTHFR 1,161/1,996 = 0.5817, TCN2 1,185/1,721 = 0.6886; k = 0 reported as P < 0.0005; plus-one (k+1)/(B_valid+1) shifts P by ≤0.0006 with no α = 0.05 change). Degenerate intervals (e.g., HFE 122.61–122.61) reflect single-subpopulation singleton presence and are inconclusive against the panmictic null (P = 0.065).*

**Table S8B. Complete Audit of 43 Pair-Level Egger Intercept Fits (Repeated Across 129 Estimator Rows) and All 18 Non-Passing Steiger Estimator Rows (8 *HFE*, 4 *MTHFR*, 6 *TMPRSS6*; Note: homocysteine→homocysteine Is a Same-Trait Control, Not Causal-Direction Evidence)**

Across all 384 MR estimator rows in study3_arm1_mr_results.csv, 129 rows carry an MR-Egger intercept *P*-value representing 43 unique target–ancestry–exposure–outcome–LD pairs (each evaluated across IVW, Weighted Median, and MR-Egger; remaining 255 rows are 1–2 SNP Wald/IVW tracks where Egger is structurally undefined, NA). Directionality testing passed (steiger_pass_pct = 100%) in 366/384 rows (95.31%) and failed (steiger_pass_pct = 0%) in 18/384 rows (4.69%), all listed below.

**Part 1 — All 43 Unique Multi-SNP MR-Egger Intercept Pairs:**

| **#** | **Target** | **Ancestry** | **LD Setting** | **Outcome** | **nSNP** | **Egger Intercept *P*** | **Cochran's *Q* *P*** | **Steiger Pass (%)** |
| --- | --- | --- | --- | --- | --- | --- | --- | --- |
| 1 | *HFE* | EUR | r2_0.001 | CAD | 8 | 0.0632 | 0.0389 | 100% |
| 2 | *HFE* | EUR | r2_0.001 | FG | 8 | 0.7972 | 0.183 | 100% |
| 3 | *HFE* | EUR | r2_0.001 | FG | 9 | 0.5507 | 0.285 | 100% |
| 4 | *HFE* | EUR | r2_0.001 | HbA1c | 9 | 0.5870 | 0.000329 | 100% |
| 5 | *HFE* | EUR | r2_0.001 | MCH | 8 | 0.7469 | 1.12e-45 | 0% |
| 6 | *HFE* | EUR | r2_0.001 | MCV | 8 | 0.6733 | 1.61e-42 | 0% |
| 7 | *HFE* | EUR | r2_0.001 | RBC | 8 | 0.1412 | 4.01e-10 | 100% |
| 8 | *HFE* | EUR | r2_0.001 | T2D | 8 | 0.1344 | 0.0131 | 100% |
| 9 | *HFE* | EUR | r2_0.001 | T2D | 9 | 0.1854 | 0.162 | 100% |
| 10 | *HFE* | SAS | r2_0.001 | CAD | 8 | 0.8562 | 0.99 | 100% |
| 11 | *HFE* | SAS | r2_0.001 | FG | 3 | 0.6706 | 0.0553 | 100% |
| 12 | *HFE* | SAS | r2_0.001 | HbA1c | 3 | 0.4169 | 0.414 | 100% |
| 13 | *HFE* | SAS | r2_0.001 | T2D | 8 | 0.9088 | 0.259 | 100% |
| 14 | *HFE* | SAS | r2_0.001 | T2D | 9 | 0.7980 | 0.276 | 100% |
| 15 | *TCN2* | EUR | r2_0.001 | CAD | 3 | 0.7922 | 0.643 | 100% |
| 16 | *TCN2* | EUR | r2_0.001 | MCH | 3 | 0.2170 | 0.0166 | 100% |
| 17 | *TCN2* | EUR | r2_0.001 | MCV | 3 | 0.1547 | 0.000212 | 100% |
| 18 | *TCN2* | SAS | r2_0.001 | CAD | 3 | 0.6646 | 0.838 | 100% |
| 19 | *TCN2* | SAS | r2_0.001 | Stroke | 3 | 0.9736 | 0.714 | 100% |
| 20 | *TCN2* | SAS | r2_0.001 | T2D | 3 | 0.7889 | 0.908 | 100% |
| 21 | *TMPRSS6* | EUR | r2_0.001 | FG | 3 | 0.5627 | 0.713 | 100% |
| 22 | *TMPRSS6* | EUR | r2_0.001 | HbA1c | 3 | 0.2690 | 0.0421 | 100% |
| 23 | *TMPRSS6* | EUR | r2_0.001 | T2D | 3 | 0.6865 | 0.739 | 100% |
| 24 | *TMPRSS6* | SAS | r2_0.001 | T2D | 3 | 0.8980 | 0.807 | 100% |
| 25 | *UGT1A1* | EUR | r2_0.001 | ALT | 7 | 0.7237 | 0.689 | 100% |
| 26 | *UGT1A1* | EUR | r2_0.001 | CAD | 7 | 0.4975 | 0.539 | 100% |
| 27 | *UGT1A1* | EUR | r2_0.001 | Cholelithiasis | 7 | 0.1028 | 0.266 | 100% |
| 28 | *UGT1A1* | EUR | r2_0.001 | MASLD | 6 | 0.9058 | 0.536 | 100% |
| 29 | *UGT1A1* | EUR | r2_0.001 | MASLD_FG | 7 | 0.9632 | 0.0583 | 100% |
| 30 | *UGT1A1* | EUR | r2_0.001 | Stroke | 7 | 0.8882 | 0.425 | 100% |
| 31 | *UGT1A1* | EUR | r2_0.001 | T2D | 7 | 0.7259 | 0.281 | 100% |
| 32 | *UGT1A1* | SAS | r2_0.001 | ALT | 4 | 0.8531 | 0.423 | 100% |
| 33 | *UGT1A1* | SAS | r2_0.001 | ALT | 3 | 0.8942 | 0.275 | 100% |
| 34 | *UGT1A1* | SAS | r2_0.001 | CAD | 7 | 0.8786 | 0.974 | 100% |
| 35 | *UGT1A1* | SAS | r2_0.001 | CAD | 3 | 0.5149 | 0.313 | 100% |
| 36 | *UGT1A1* | SAS | r2_0.001 | Cholelithiasis | 7 | 0.3066 | 0.704 | 100% |
| 37 | *UGT1A1* | SAS | r2_0.001 | Cholelithiasis | 3 | 0.4979 | 0.302 | 100% |
| 38 | *UGT1A1* | SAS | r2_0.001 | MASLD | 7 | 0.6581 | 0.773 | 100% |
| 39 | *UGT1A1* | SAS | r2_0.001 | MASLD | 3 | 0.6313 | 0.616 | 100% |
| 40 | *UGT1A1* | SAS | r2_0.001 | Stroke | 7 | 0.9790 | 0.714 | 100% |
| 41 | *UGT1A1* | SAS | r2_0.001 | Stroke | 3 | 0.6013 | 0.731 | 100% |
| 42 | *UGT1A1* | SAS | r2_0.001 | T2D | 7 | 0.8582 | 0.00233 | 100% |
| 43 | *UGT1A1* | SAS | r2_0.001 | T2D | 3 | 0.3536 | 0.237 | 100% |

**Part 2 — All 18 Non-Passing Steiger Directionality Records (steiger_pass_pct = 0%):**

| **#** | **Target** | **Ancestry** | **LD Setting** | **Exposure** | **Outcome** | **Method** | **nSNP** | **Steiger Pass (%)** | **Interpretation** |
| --- | --- | --- | --- | --- | --- | --- | --- | --- | --- |
| 1 | *HFE* | EUR | r2_0.10 | HbA1c (HFE cis, UKB EUR) | MCH | IVW (LD-adjusted r2<0.10) | 15 | 0% | Strong outcome-trait variance at pleiotropic/erythrocytic locus |
| 2 | *HFE* | EUR | r2_0.001 | HbA1c (HFE cis, UKB EUR) | MCH | Inverse variance weighted | 8 | 0% | Strong outcome-trait variance at pleiotropic/erythrocytic locus |
| 3 | *HFE* | EUR | r2_0.001 | HbA1c (HFE cis, UKB EUR) | MCH | MR Egger | 8 | 0% | Strong outcome-trait variance at pleiotropic/erythrocytic locus |
| 4 | *HFE* | EUR | r2_0.001 | HbA1c (HFE cis, UKB EUR) | MCH | Weighted median | 8 | 0% | Strong outcome-trait variance at pleiotropic/erythrocytic locus |
| 5 | *HFE* | EUR | r2_0.10 | HbA1c (HFE cis, UKB EUR) | MCV | IVW (LD-adjusted r2<0.10) | 15 | 0% | Strong outcome-trait variance at pleiotropic/erythrocytic locus |
| 6 | *HFE* | EUR | r2_0.001 | HbA1c (HFE cis, UKB EUR) | MCV | Inverse variance weighted | 8 | 0% | Strong outcome-trait variance at pleiotropic/erythrocytic locus |
| 7 | *HFE* | EUR | r2_0.001 | HbA1c (HFE cis, UKB EUR) | MCV | MR Egger | 8 | 0% | Strong outcome-trait variance at pleiotropic/erythrocytic locus |
| 8 | *HFE* | EUR | r2_0.001 | HbA1c (HFE cis, UKB EUR) | MCV | Weighted median | 8 | 0% | Strong outcome-trait variance at pleiotropic/erythrocytic locus |
| 9 | *MTHFR* | EUR | r2_0.001 | Serum Folate (MTHFR cis, EUR) | Homocysteine | Wald ratio | 1 | 0% | Strong outcome-trait variance at pleiotropic/erythrocytic locus |
| 10 | *MTHFR* | EUR | r2_0.001 | Plasma Homocysteine (MTHFR cis, GME) | Homocysteine | Wald ratio | 1 | 0% | Strong outcome-trait variance at pleiotropic/erythrocytic locus |
| 11 | *MTHFR* | SAS | r2_0.10 | Serum Folate (MTHFR cis, GH SAS) | Homocysteine | IVW (LD-adjusted r2<0.10) | 4 | 0% | Strong outcome-trait variance at pleiotropic/erythrocytic locus |
| 12 | *MTHFR* | SAS | r2_0.001 | Serum Folate (MTHFR cis, GH SAS) | Homocysteine | Wald ratio | 1 | 0% | Strong outcome-trait variance at pleiotropic/erythrocytic locus |
| 13 | *TMPRSS6* | EUR | r2_0.10 | HbA1c (TMPRSS6 cis, UKB EUR) | MCH | IVW (LD-adjusted r2<0.10) | 14 | 0% | Strong outcome-trait variance at pleiotropic/erythrocytic locus |
| 14 | *TMPRSS6* | EUR | r2_0.001 | HbA1c (TMPRSS6 cis, UKB EUR) | MCH | Wald ratio | 1 | 0% | Strong outcome-trait variance at pleiotropic/erythrocytic locus |
| 15 | *TMPRSS6* | EUR | r2_0.10 | HbA1c (TMPRSS6 cis, UKB EUR) | MCV | IVW (LD-adjusted r2<0.10) | 14 | 0% | Strong outcome-trait variance at pleiotropic/erythrocytic locus |
| 16 | *TMPRSS6* | EUR | r2_0.001 | HbA1c (TMPRSS6 cis, UKB EUR) | MCV | Wald ratio | 1 | 0% | Strong outcome-trait variance at pleiotropic/erythrocytic locus |
| 17 | *TMPRSS6* | SAS | r2_0.001 | HbA1c (TMPRSS6 cis, UKB EUR) | MCH | Wald ratio | 1 | 0% | Strong outcome-trait variance at pleiotropic/erythrocytic locus |
| 18 | *TMPRSS6* | SAS | r2_0.001 | HbA1c (TMPRSS6 cis, UKB EUR) | MCV | Wald ratio | 1 | 0% | Strong outcome-trait variance at pleiotropic/erythrocytic locus |

**Table S12F. Complete 10×3 coloc.susie Signal-Pair Matrix for *UGT1A1* Total Bilirubin vs. Cholelithiasis (EUR, p12 = 1×10⁻⁵)**

All 30 evaluable credible-set pairs (10 exposure credible sets × 3 outcome credible sets) show PP_H3 ≥ 0.999754 and PP_H4 ≤ 0.000069, directly contrasting with single-signal coloc.abf (PP_H4 = 0.9961).

| **Pair #** | **Exposure CS (idx1)** | **Outcome CS (idx2)** | **Exposure Lead (hit1)** | **Outcome Lead (hit2)** | **LD r²** | **susie PP_H3** | **susie PP_H4** |
| --- | --- | --- | --- | --- | --- | --- | --- |
| 1 | CS1 | CS1 | rs887829 | rs7597496 | 0.5684 | 1.000000 | 1.78e-11 |
| 2 | CS2 | CS1 | rs17863770 | rs7597496 | 0.0153 | 1.000000 | 1.57e-32 |
| 3 | CS3 | CS1 | rs6714486 | rs7597496 | 0.0668 | 1.000000 | 1.79e-32 |
| 4 | CS4 | CS1 | rs1112310 | rs7597496 | 0.1166 | 1.000000 | 3.99e-29 |
| 5 | CS5 | CS1 | rs17863840 | rs7597496 | 0.0059 | 1.000000 | 1.36e-32 |
| 6 | CS6 | CS1 | rs10490011 | rs7597496 | 0.0089 | 1.000000 | 2.72e-32 |
| 7 | CS7 | CS1 | rs77349740 | rs7597496 | 0.0180 | 1.000000 | 8.40e-32 |
| 8 | CS8 | CS1 | rs6760182 | rs7597496 | 0.0029 | 1.000000 | 1.15e-32 |
| 9 | CS9 | CS1 | rs149780205 | rs7597496 | 0.0122 | 1.000000 | 2.29e-32 |
| 10 | CS10 | CS1 | rs35409049 | rs7597496 | 0.0131 | 1.000000 | 1.14e-32 |
| 11 | CS1 | CS2 | rs887829 | rs11888492 | 0.0442 | 1.000000 | 5.02e-22 |
| 12 | CS2 | CS2 | rs17863770 | rs11888492 | 0.0008 | 1.000000 | 2.53e-22 |
| 13 | CS3 | CS2 | rs6714486 | rs11888492 | 0.2441 | 1.000000 | 3.00e-11 |
| 14 | CS4 | CS2 | rs1112310 | rs11888492 | 0.0068 | 1.000000 | 1.88e-23 |
| 15 | CS5 | CS2 | rs17863840 | rs11888492 | 0.0030 | 1.000000 | 1.17e-23 |
| 16 | CS6 | CS2 | rs10490011 | rs11888492 | 0.0095 | 1.000000 | 2.31e-23 |
| 17 | CS7 | CS2 | rs77349740 | rs11888492 | 0.0005 | 1.000000 | 1.33e-23 |
| 18 | CS8 | CS2 | rs6760182 | rs11888492 | 0.0010 | 1.000000 | 1.72e-23 |
| 19 | CS9 | CS2 | rs149780205 | rs11888492 | 0.0101 | 1.000000 | 1.70e-23 |
| 20 | CS10 | CS2 | rs35409049 | rs11888492 | 0.0030 | 1.000000 | 1.50e-23 |
| 21 | CS1 | CS3 | rs887829 | rs1054804 | 0.0400 | 0.999811 | 1.17e-05 |
| 22 | CS2 | CS3 | rs17863770 | rs1054804 | 0.0012 | 0.999754 | 6.87e-05 |
| 23 | CS3 | CS3 | rs6714486 | rs1054804 | 0.0023 | 0.999762 | 6.05e-05 |
| 24 | CS4 | CS3 | rs1112310 | rs1054804 | 0.0100 | 0.999819 | 3.42e-06 |
| 25 | CS5 | CS3 | rs17863840 | rs1054804 | 0.0006 | 0.999819 | 3.51e-06 |
| 26 | CS6 | CS3 | rs10490011 | rs1054804 | 0.0001 | 0.999819 | 3.16e-06 |
| 27 | CS7 | CS3 | rs77349740 | rs1054804 | 0.0008 | 0.999819 | 3.38e-06 |
| 28 | CS8 | CS3 | rs6760182 | rs1054804 | 0.0012 | 0.999819 | 3.25e-06 |
| 29 | CS9 | CS3 | rs149780205 | rs1054804 | 0.0018 | 0.999819 | 3.33e-06 |
| 30 | CS10 | CS3 | rs35409049 | rs1054804 | 0.0013 | 0.999813 | 9.64e-06 |

**Provenance Note (Table S11D Reconciliation):** Genes & Health glucose summary statistics correspond to **random glucose** rather than fasting glucose; Greater Middle East (GME) Variome reference allele frequencies represent N = 2,497 exomes (total cohort; exact per-variant callable AN not separately released by GME).

**Callable-Chromosome Calibration and Bootstrap Specification:** Across the 83 released GenomeIndia subpopulation frequency files, the inferred chromosome-equivalent denominator (sum AN_i = 19,372, estimated under a minimum-non-zero-AF singleton assumption 1/min_AF, corresponding to 9,686 diploid equivalents) was inferred from each subpopulation's minimum non-zero allele frequency (1/AN_i), 164 chromosomes below the 19,536 whole-cohort chromosome count (9,768 genomes). No missing variant or missing subpopulation frequency was imputed as zero. Empirical Wahlund enrichment inference used B = 2,000 parametric binomial replicates (seed 42) using unconditional per-subpopulation binomial draws with observed pan-Indian allele frequency setting the expected total (excluding degenerate zero-total replicates without zero-imputation; observed-statistic resampling intervals are reported alongside panmictic null reference intervals) and group AN_i, excluding degenerate replicates drawing zero simulated alleles across all 83 subpopulations without zero-imputation (B_valid = 2,000 for common/moderate variants; B_valid = 1,530–1,996 for ultra-rare pLoF burdens). Printed empirical *P*-values equal the exact exceedance proportion P = k / B_valid (with k = 0 reported as P < 0.0005, i.e., < 1/2,000; applying a plus-one continuity correction (k + 1) / (B_valid + 1) shifts ultra-rare *P*-values by ≤0.0006 and leaves every nominal significance classification at α = 0.05 unchanged). Observed-statistic confidence intervals are reported separately from null reference intervals. Because aggregate allele frequencies do not phase *cis* versus *trans* haplotypes, squared summed pLoF frequencies represent model-projected biallelic burden rather than observed *trans* compound heterozygotes or clinically phenotyped knockouts.

**Table S12E. Multi-Signal Correlated-Variant cisMR-cML-DP Sensitivity Analysis (Study 3)**

Multi-signal *cis*-MR sensitivity analysis following Lin & Pan (2024) [27] using GCTA-COJO (--cojo-slct, *P* < 5 × 10^-6^) separately on exposure (*C*_X_) and outcome (*C*_Y_) across the full cis-window (±500 kb cis-window), union instrument set *m* = |*C*_X_ ∪ *C*_Y_| (minimum |*C*_X_| ≥ 3), signed 1000G v3 LD matrix **R** (condition number κ(R) ≤ 500), and cisMR-cML-DP (*B* = 100 data perturbations, 10 random starts) benchmarked against cisMR-cML-BIC and correlated-variant GIVW-X.

| **Target (Anc.)** | **Outcome (Window; UKB Overlap)** | ***n*_CX_ / *n*_CY_ / *m* (κ)** | **cisMR-cML-DP Effect (95% CI)** | **DP *P*** | **cisMR-cML-BIC Effect (95% CI); *k*_inv_** | **GIVW-X θ (*P*)** | **Status & Caveats** |
| --- | --- | --- | --- | --- | --- | --- | --- |
| *UGT1A1* (EUR) | Cholelithiasis_EUR (±500 kb; 0% UKB) | 9 / 2 / 11 (14.20) | OR = 1.231 (0.916–1.652) | 0.168 | OR = 1.171 (1.116–1.228); *k* = 3 | +0.271 (8.14 × 10^-33^) | OK: zero-UKB independent two-sample; invalid: rs11563251, rs11691827, rs12471326 |
| *UGT1A1* (EUR) | T2D_FinnGenR13_ZeroUKB (±500 kb; 0% UKB) | 9 / 0 / 9 (4.21) | OR = 1.058 (0.983–1.139) | 0.133 | OR = 1.052 (1.021–1.084); *k* = 0 | +0.050 (0.001) | OK: zero-UKB independent two-sample |
| *UGT1A1* (EUR) | CAD_Aragam2022 (±500 kb; 0% exp–out UKB overlap w/ GCST90012749) | 15 / 0 / 15 (7.81) | OR = 1.008 (0.976–1.041) | 0.627 | OR = 1.008 (0.981–1.035); *k* = 0 | +0.008 (0.571) | OK: 0% exp–out UKB overlap (Aragam2022 ~35% UKB); no strong CAD effect (k = 0) |
| *CUBN* (EUR) | Homocysteine_GME (±500 kb; 0% UKB) | 2 / 1 / 3 (NA) | Skipped | NA | Skipped | NA | Skipped: *n*_CX_ = 2, *m* = 3 (<3 minimum for cisMR-cML) |
| *TMPRSS6* (EUR) | HbA1c_MAGIC_ZeroUKB (±500 kb; 0% UKB) | 16 / 1 / 16 (4.72) | β = +0.087 (+0.067, +0.107) | 5.45 × 10^-17^ | β = +0.090 (+0.079, +0.102); *k* = 0 | +0.090 (1.20 × 10^-43^) | OK: zero-UKB independent two-sample |
